# Cardiothoracic ratio on frontal projections of expiratory images synthesised from inspiratory computed tomography using diaphragm excursion and literature values

**DOI:** 10.64898/2026.12.28.26371643

**Authors:** Tatsuyoshi Ikenoue, Takayuki Myose, Ryohei Fujisaki, Takehiro Matsui, Tomoko Tateyama, Minako Azuma

## Abstract

The cardiothoracic ratio varies with the respiratory phase because the transverse cardiac diameter and thoracic width change separately. We tested whether literature values for components of respiratory deformation, combined in one individual’s image, could reproduce this ratio on frontal projections. From inspiratory computed tomography (CT) in three public datasets (38 cases), expiratory images were synthesised using a displacement field determined by literature values and one measured number, the individual’s diaphragm excursion obtained from the paired expiratory CT. The primary quantity, decision rule and exclusion criteria were registered before any image was created and amended once before the full run. In 4D-Lung, DIR-Lab 4DCT and DIR-Lab COPDgene (19, 8 and 9 pairs, respectively), the ratio of the synthesised image was not shown to be closer to measurement than that of the unmodified inspiratory image. The median errors were 0.86, 0.98 and 6.31 percentage points for the unmodified inspiratory images and 0.70, 1.14 and 4.10 for the synthesised images. Post hoc Hodges–Lehmann estimates of the per-case difference in error were −0.05, −0.09 and 1.67 percentage points, each with a 95% confidence interval including zero. Given the few pairs, these data establish neither a benefit of synthesis nor its absence.

## Introduction

Quantities measured on chest radiographs vary with the respiratory phase at exposure. The cardiothoracic ratio, which is the transverse cardiac diameter divided by the inner thoracic diameter, has been used as a guide to heart size [1]. The numerator and denominator change separately with respiration. During expiration, the diaphragm rises, the position and shape of the heart change, and the thoracic width changes. The change in the ratio depends on both changes and cannot be determined from either alone. A study of supine patients imaged before cardiac surgery found that the cardiothoracic ratio was higher at quiet expiration than at inspiration [2]. In paired inspiratory and expiratory computed tomography (CT) scans of patients with lung or airway disease, the transverse cardiac diameter measured on axial images was reported to be larger and the transverse diameter of the lungs smaller at expiration [3].

The deformation of the chest from inspiration to expiration has been measured component by component: the diaphragm excursion is not uniform from front to back [4–7], the heart moves craniocaudally with the diaphragm [8, 9], the craniocaudal length of the heart changes [8] (see also [10] for the outline of the pericardial sac in patients during quiet free breathing), the width of the thorax changes [3, 7], and the transverse cardiac diameter changes [3].

To combine these values for an individual and estimate a quantity on the frontal image, at least four assumptions are made.

The first is that the values can be used across individuals and conditions. The values were obtained in different subjects, body positions and breathing conditions (Supplementary Table S1). Some source reports state that, because interindividual variation is large, coefficients or models should be determined for each individual [9, 11, 12].

The second is that the quantity measured for an individual determines the magnitude of the remaining components. Respiratory motion at points within the lungs has been represented as a linear function of a surrogate [13, 14]. For the craniocaudal position of the heart, a linear relationship with the diaphragm position has been reported within the range of quiet breathing and for displacements of up to approximately 40 mm in breath-hold scans [8, 11]. These reports also show that the coefficients vary widely among individuals. The thoracic width and transverse cardiac diameter have been reported as ratios between the two respiratory phases [3, 7]. The components of rib motion have been reported to differ between quiet breathing and large changes up to maximal inspiration [15]. The magnitude of volume changes within the lungs has been reported to be difficult to estimate from an image of one phase alone [16].

The third is that components measured separately can be combined into a single deformation. The heart has been reported to rotate and deform in addition to translating [9, 12].

The fourth is that a field built from a limited set of components reproduces the quantity on the projection. Because the quantities on the frontal image are determined by the outermost positions of the contours of the heart and thorax, they also depend on the deformation in regions that have not been measured as components.

Whether these values, combined for an individual with only the diaphragm excursion measured, reproduce quantities measured on a frontal projection can be examined by comparing synthesised and measured images.

Many studies have created an image of another respiratory phase from CT in one phase [17]. Some methods learn intensities and produce expiratory intensities aligned with the inspiratory shape [18–23], others build a motion model from groups of people and apply it to individual single-phase CT [24–27], others generate the displacement field by learning [28, 29], and one defines the form using linear expressions based on anatomy and respiratory mechanics and measures the magnitude of each component in the individual’s fluoroscopic images [30]. Other methods generate images at intermediate phases from the patient’s paired CT scans [31, 32] or from the patient’s own four-dimensional CT (4D-CT) [33], or predict motion during treatment from preceding images [34, 35]. Setting the deformation magnitude using a single number has previously been achieved using a change in lung air volume [24] or the displacement amplitude of the diaphragm dome [29]. An example of a simple, non-individualised model cited in a review [17] is a study that expresses the craniocaudal position of the heart as a linear function of the diaphragm position [8].

The methods reported were validated mainly within the lungs, using landmark errors, tumour position and overlap, lung contour and volume, image intensity similarity and diaphragm position. One report assessed the overlap of organs, including the heart [36], and others limited the domain of the model to the lungs [24–26]. The authors reported several limitations for regions outside the lungs. Reports on intensity-based learning do not address shape or position [18, 22]. A study using a model of predetermined form did not account for the deformation of the heart and showed a case in which the generated images did not agree at the heart [30]. A report on generating intermediate phases from two phases notes that it does not account for motion around the heart [31]. A report that generated a field from the diaphragm waveform stated that a one-dimensional waveform may not represent the motion of the heart [29], and another identified the absence of sliding along the chest wall as a limitation [28]. A smooth displacement field cannot represent an abrupt change in the direction of motion at the boundary between the lung and the chest wall, and the field can be incorrect even when the images appear to agree [37]. The cardiothoracic ratio is determined by the contour of the heart and the inner margin of the thorax. Therefore, quantities on the frontal image depend not on regions within the lungs, where earlier methods were mainly validated, but on regions where the authors identified limitations. Landmark agreement within the lungs does not by itself guarantee agreement of quantities on frontal images.

An expiratory image was synthesised from each inspiratory CT scan. The displacement field was determined using literature values and diaphragm excursion measured from the same individual’s inspiratory and expiratory CT. This study aimed to examine whether the cardiothoracic ratio measured on the frontal projection of the synthesised image was closer to that from the measured expiratory CT than the ratio from the unmodified inspiratory image.

Corrections for respiration and the verification of body position and geometry are reported separately.

## Methods

### Study design

This study tested a method for image synthesis using publicly available CT data. For each individual, an expiratory image was synthesised from inspiratory CT with a displacement field, and the cardiothoracic ratio on its frontal projection was compared with the value measured using the same tools on the individual’s measured expiratory CT scan (Fig. 1). The synthesis used one value derived from the measured expiration: the diaphragm excursion. The primary quantity, decision rule, wording for each outcome and exclusion criteria were registered before any synthesised image was created and amended once before the full run. Neither the authors nor any language model session saw a comparison between the synthesised images and measurements until the run was finished. The timing of the decisions and the information available at each stage are shown in Supplementary Table S4. Details are provided in the Supplementary Methods.

**Figure 1.**
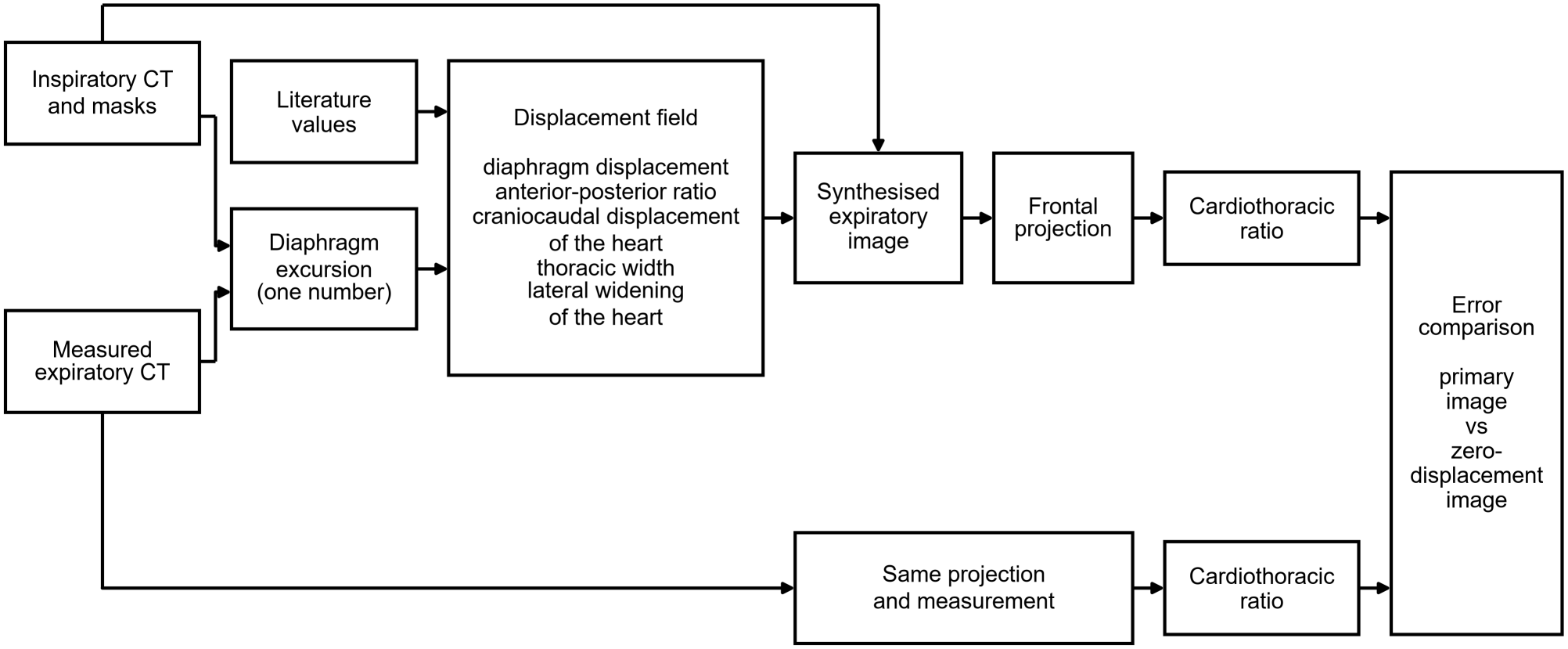
Synthesis and measurement. The diaphragm excursion (one number) is obtained from the masks of the inspiratory and measured expiratory computed tomography (CT) scans. The diaphragm excursion and the literature values set the displacement field, which has five components: diaphragm displacement, anterior-posterior ratio, craniocaudal displacement of the heart, thoracic width, and lateral widening of the heart. The inspiratory CT and the displacement field are used to generate the synthesised expiratory image; its frontal projection is used to measure the cardiothoracic ratio. The measured expiratory CT undergoes the same projection and measurement procedure to obtain its cardiothoracic ratio. Both cardiothoracic ratios are used in the error comparison (primary image vs zero-displacement image). The zero-displacement image is the inspiratory CT passed through the same steps with a zero-displacement field.

### Datasets

Three public datasets were used in this study (Table 1). The DIR-Lab COPDgene dataset comprises 10 pairs of breath-hold CT scans acquired in the supine position at maximum-effort inspiration and normal end-expiration from participants in a study of chronic obstructive pulmonary disease [38]. DIR-Lab 4DCT comprises treatment-planning 4D-CT scans of 10 patients with oesophageal or lung cancer, acquired during quiet breathing [39, 40]; the maximum inhalation and exhalation phases were used for nine cases; one case was excluded because the region outside the reconstruction circle was filled. 4D-Lung comprises 4D-CT scans of 20 patients with locally advanced non-small-cell lung cancer [41–43]; the 0% and 50% phases of the first session were used for 19 individuals; one was excluded because no series were labelled as these phases. To assign literature values, a dataset was placed in the "deep" category if its original report described the inspiratory breath-hold with a word corresponding to "maximum" (DIR-Lab COPDgene), and in the "quiet" category otherwise (the two 4D-CT datasets).

**Table 1.** Datasets.

| **Dataset** | **Subjects (wording of the original reports)** | **Cases used** | **Two phases** | **Body position** | **Category** | **Source** |
|---|---|---|---|---|---|---|
| DIR-Lab COPDgene | Cases randomly selected from a genetic study of chronic obstructive | 10 | Breath-hold at maximum-effort inspiration and breath-hold at | Supine (original report) | Deep | [38] |
| **Dataset** | **Subjects (wording of the original reports)** | **Cases used** | **Two phases** | **Body position** | **Category** | **Source** |
|  | pulmonary disease |  | normal end-expiration |  |  |  |
| DIR-Lab 4DCT | Patients with oesophageal or lung cancer who underwent treatment-planning 4D-CT | 9 (one of 10 cases was excluded because the region outside the reconstruction circle was filled) | T00 (maximum inhalation phase) and T50 (maximum exhalation phase) | Supine (the report on five of the cases states this for the 10 patients) | Quiet | [39, 40] |
| 4D-Lung | Patients with locally advanced non-small-cell lung cancer | 19 (one of 20 individuals was excluded before any image was opened because no series were labelled as the 0% and 50% phases in the first session) | The 0% phase (end of inspiration in the original report) and the 50% phase of the first session | Not stated in the original report; head-first supine in the headers of all 38 selected phases | Quiet | [41–43] |

Note: In 4D-Lung, the lung mask volume at the 50% phase was smaller than that at the 0% phase in 18 of the 19 individuals; the remaining individual was not excluded.

### Segmentation

Masks of the five lung lobes, heart, liver, stomach, spleen, trachea, aorta, vertebrae and ribs were generated from both CT scans using TotalSegmentator (https://github.com/wasserth/TotalSegmentator; version 2.17.0 recorded for 4D-Lung and not recorded for the two DIR-Lab datasets; Supplementary Methods) [44]. The portion of the heart mask cranial to the level 20 mm caudal to the tracheal bifurcation was removed.

### Input: diaphragm excursion

Diaphragm excursion was the only value derived from the expiratory CT that was used for synthesis. The height of the lung base surface was averaged over all positions containing the lung, and the height of the centroid of the eighth thoracic vertebra was subtracted. The difference in this value between the two phases (expiration minus inspiration; positive when the diaphragm moved cranially at expiration) was taken as the diaphragm excursion, as computed from the masks. From the inspiratory phase, the CT scan and its masks were used.

### Displacement field

The CT scan and masks were warped using the same field. Inside the thoracic cavity, the field had craniocaudal and transverse components; outside the cavity (ribs, vertebrae and body wall), only the thoracic width component was applied. The components and their values are listed in Table 2. The craniocaudal components were the cranial displacement of the diaphragm; its anterior-posterior ratio (2.07) [4–7]; the craniocaudal displacement of the heart (the diaphragm excursion multiplied by 0.40) [9]; and the craniocaudal stretch of the heart (the diaphragm excursion multiplied by 0 or 0.30) [8, 10]. On each side, the diaphragm surface was the part of the lung base with the liver mask (right) or the spleen mask (left) within 15 mm below it; the stomach mask was not used. The highest part of this surface was taken as the dome, and the dome and the anterior and posterior ends of the surface set the height profile and the anterior and posterior positions (Supplementary Methods). The left dome is therefore the highest part of the lung base above the spleen mask and is not necessarily the dome of the left hemidiaphragm. The field was calculated so that the mean displacement of the lung base surface was equal to the diaphragm excursion. The transverse components were defined by the resulting shape. In the synthesised image, the thoracic width and transverse cardiac diameter were fixed ratios of those at inspiration, not tied to the diaphragm excursion. In the deep category, the thoracic width was multiplied by 0.95, and the transverse cardiac diameter was multiplied by 1.05 [3]; in the quiet category, the corresponding factors for thoracic width and transverse cardiac diameter were 1/1.01 [7] and 1.00, respectively. By construction, the literature values changed the cardiothoracic ratio by a factor of approximately 1.11 in the deep category and by approximately 1% in the quiet category.

**Table 2.** Components of the displacement field and their values.

| **Component** | **Form** | **Value in the primary image (sensitivity values)** | **Source of the value** | **In the primary image** |
|---|---|---|---|---|
| Cranial displacement of the diaphragm | Product of a magnitude at each left-right and anterior-posterior position and a profile that depends only on height (1 caudal to the dome, decreasing linearly to 0 at the lung apex) | The individual's diaphragm excursion | Measured inspiratory and expiratory masks of the individual | Yes |
| Anterior-posterior ratio (posterior divided by anterior) | Weight of 1 anterior to the anterior position, the ratio posterior to the posterior position, varying linearly in between | 2.07 (1.60, 2.52) | Median of the representative values of four reports [4–7] | Yes |
| Mediolateral ratio | Not applied | — | — | No |
| Craniocaudal displacement of the heart | The centre of the heart is displaced cranially by the diaphragm excursion multiplied by the ratio | 0.40 (0.28, 0.56) | [9] | Yes |
| Craniocaudal stretch of the heart | The displacement within the heart changes in proportion to the craniocaudal distance from its centre; the ratio is the difference over the whole craniocaudal length of the heart | Images made at both 0 and 0.30 | Difference between the slopes of the upper and lower borders of the heart against the diaphragm position (0.62 and 0.92) [8]; direction supported by [10] | Decided by the registered rule (see Results) |
| Thoracic width | The whole body is scaled laterally by a fixed ratio; not tied to the diaphragm excursion | Deep category: × 0.95. Quiet category: × 1/1.01 | Deep: [3]. Quiet: [7] | Yes |
| Lateral widening of the | The heart is widened | Deep category: × | Deep: [3]. No value | Yes |
| **Component** | **Form** | **Value in the primary image (sensitivity values)** | **Source of the value** | **In the primary image** |
| heart | laterally so that the transverse cardiac diameter of the synthesised image is a fixed ratio of that at inspiration; not tied to the diaphragm excursion | 1.05. Quiet category: 1.00 | was assigned for quiet breathing |  |

The dome and the diaphragm surface are defined in Methods; on the left, they refer to the lung base above the spleen mask.

### Images

The set of images was fixed at registration. The primary image incorporated the diaphragm displacement, anterior-posterior ratio, craniocaudal displacement of the heart, thoracic width and lateral widening of the heart. The zero-displacement image (inspiratory CT passed through the same tools with a zero-displacement field) was used as the comparator in the primary test. Whether the stretch of the heart was included in the primary image was determined from the synthesised images alone using a registered rule (Supplementary Methods). The remaining images are shown in Supplementary Table S2.

### Frontal projection and quantities evaluated

The projections and quantities were computed from the synthesised and measured expiratory images using the same tools, versions and arguments. The projection diverged from a point source anterior to the body onto a posterior detector. The primary quantity, the only one used for the decision, was the cardiothoracic ratio: the transverse cardiac diameter on the projection (the distance between the left and right ends of the projected heart mask) divided by the inner thoracic diameter on the projection (the width between the inner margins of the ribs, measured in the volume in a band 20 mm above and below the centroid of the eighth thoracic vertebra and converted by the magnification at that depth). This definition differs from the cardiothoracic ratio measured on a radiograph. The synthesised and measured images were compared using the same definition. Six secondary quantities were also evaluated (Supplementary Methods). The craniocaudal position of the diaphragm was not evaluated because diaphragm excursion is an input, and agreement follows from the construction. For each case, the error was the absolute difference between the quantity of the synthesised image and that of the measured expiratory image.

### Decision rule

In the primary test, the error in the cardiothoracic ratio of the primary image was compared with that of the zero-displacement image, paired by case, using the Wilcoxon signed-rank test (two-sided, 5%) once per dataset, three times in total; the datasets were not pooled. The test and its settings were fixed at registration. The assumption that the paired differences are symmetrically distributed was not assessed, and no adjustment for multiplicity was made. The wording for each of the three outcomes was fixed at registration (Supplementary Table S2). If a difference could not be stated, the wording was that it could not be shown that the cardiothoracic ratio of the synthesised image is closer to measurement than when the inspiratory image is used unmodified. No absolute margins were established for agreement. Secondary readings and quantities were reported in the tables without statistical testing. In a sensitivity analysis added when the plan was amended, the primary comparison was repeated in cases in which the primary image was not flagged for the lung touching an end face.

### Exclusion criteria

The exclusion criteria and flags are provided in the Supplementary Methods. No images were restored after the values had been seen.

### Independence

Table 3 shows, for each component, whether its value was obtained without the test data and chosen before they were seen. The craniocaudal components were determined without seeing the data of the 19 individuals in 4D-Lung; this applies within the range of quiet breathing. The primary image as a whole is not independent of the test data, because the transverse components were selected after the measured values had been seen.

**Table 3.** Independence of the components from the test data.

| **Component** | **Was the value obtained independently of the test data?** | **Was the choice made before the test data were seen?** |
|---|---|---|
| Diaphragm excursion | No (obtained from the measured expiration for each case). For this reason, the craniocaudal position of the diaphragm is not evaluated | — |
| Anterior-posterior ratio | Literature value | In the 9 cases of DIR-Lab 4DCT, the choice to include it is not independent (it was adopted after being checked in these data). In the 19 individuals of 4D-Lung, it is independent |
| Not including the mediolateral ratio | — | Not independent in the 9 cases of DIR-Lab 4DCT. Independent in the 19 individuals of 4D-Lung |
| Craniocaudal displacement of the heart | Literature value | The literature was collected after the values for the 9 cases in DIR-Lab 4DCT had been seen. Independent in the 19 individuals of 4D-Lung |
| Craniocaudal stretch of the heart | Direction and value from the literature | No record. Independent in the 19 individuals of 4D-Lung |
| Thoracic width, transverse cardiac diameter | Literature values. Not derived from the public data | No. The decision to include them in the primary image and the selection of their values were made after measured values had been seen |
| Width coefficient of the sensitivity image | Derived from DIR-Lab COPDgene. Not independent in that dataset | — |
| Numbers of the replacement construction (20 mm, 30 mm, 0.2, 1.8, four slice thicknesses) | Decided only from synthetic volumes and formulas | Neither measured data nor quantities of synthesised images were seen |

### Verification of the tools, registration and changes from the plan

The tools were verified in a separate language model session before use on real data (Supplementary Tables S3 and S19), and the plan was registered in Open Science Framework (OSF) Registries (https://osf.io/8eh9v, 6 December 2026) and amended once before the full run (https://osf.io/p3v4q, 9 December 2026) [45, 46]. The amendment, two deviations from the plan and the details of decisions made before the values were observed are provided in the Supplementary Methods and Supplementary Table S5.

### Analysis not in the registered plan

After the primary test results had been seen, two descriptive analyses were added. First, for the same pairs, the error of the primary image was subtracted from that of the zero-displacement image for each case. For each dataset, the Hodges–Lehmann estimate (the median of all pairwise averages of the differences) and a 95% confidence interval (CI) from the exact distribution of the Wilcoxon signed-rank statistic were computed. Because there were few pairs and the distribution was discrete, the achieved confidence level was at least 95% (Supplementary Table S9). The datasets were not pooled. This analysis was not used in the primary tests. Second, the inspiratory cardiothoracic ratio multiplied by the literature ratios, without synthesis, was compared with the primary image (Supplementary Methods). The method and outcome wording were determined before the values were observed. Later, a check of how the selection of the diaphragm surface affects the left-sided inputs of the synthesis was added; no image was remade and no test was applied (Supplementary Methods; Supplementary Table S20).

### Radiograph records and the form of the components

Radiograph records from a different population were examined in an analysis that was not prespecified and did not involve either a comparison of images with measurements or the use of test data (Supplementary Methods; Supplementary Table S17). Relations were expressed as the Pearson correlation coefficient and the slope (mm per mm) of a least-squares line with intercept; values were available for all 90 participants.

### Use of large language models

Large language models (Claude Opus 5, Opus 5.5, Fable 5.1 and Fable 5.2, Anthropic) wrote the analysis plan and the tools, verified the tools in separate sessions on synthetic volumes, extracted values from the literature supplied by the authors, and drafted the manuscript; GPT-6.2 (OpenAI) critiqued drafts, after which two analyses were added. No model generated measured values. The authors reviewed all outputs and take responsibility for the content.

### Ethics

The CT data are publicly available, de-identified datasets used under their terms of use; no new data were collected from these patients. The radiograph records were obtained in a study approved by the Research Ethics Committee of the Faculty of Medicine, University of Miyazaki (approval number O-1996) and conducted in accordance with the Declaration of Helsinki. Written informed consent was obtained from all participants in that study. The use of the public CT data was covered by the same approval.

## Results

### Verification of the tools

In all 38 cases, the quantities of the zero-displacement image were identical in all digits to the values measured directly on the inspiratory image. All self-tests on synthetic volumes passed before use (Supplementary Table S19).

### Cases and images (Fig. 2)

In 38 cases from 4D-Lung, DIR-Lab 4DCT and DIR-Lab COPDgene (19, 9 and 10 cases, respectively), 514 images were generated (247, 117 and 150 images, respectively; Supplementary Table S7). There were no cases in which the diaphragm excursion could not be obtained. Twenty images were excluded under prespecified conditions (Supplementary Table S8). In one case of DIR-Lab 4DCT, a structure used to measure the primary quantity touched an end face in seven images, including the primary image. In two cases of DIR-Lab COPDgene, the composed field folded in 13 images in total (10 including the primary image in one case and 3 in the other). The primary image passed the exclusion checks in 19, 8 and 9 cases, respectively, and the primary tests were performed on these 36 pairs. Of the 247, 110 and 137 images that passed, only the lungs touched an end face in 119, 44 and 112 images, respectively. Among the primary images included in the primary test, 10 of 19, 3 of 8 and 8 of 9 images, respectively, were flagged for the lung touching an end face. These flagged images were not excluded. Images containing the anterior-posterior ratio were generated in all 38 cases, and sensitivity images were generated in all cases in which they were to be made. There were no cases with empty tracheal masks.

**Figure 2.**
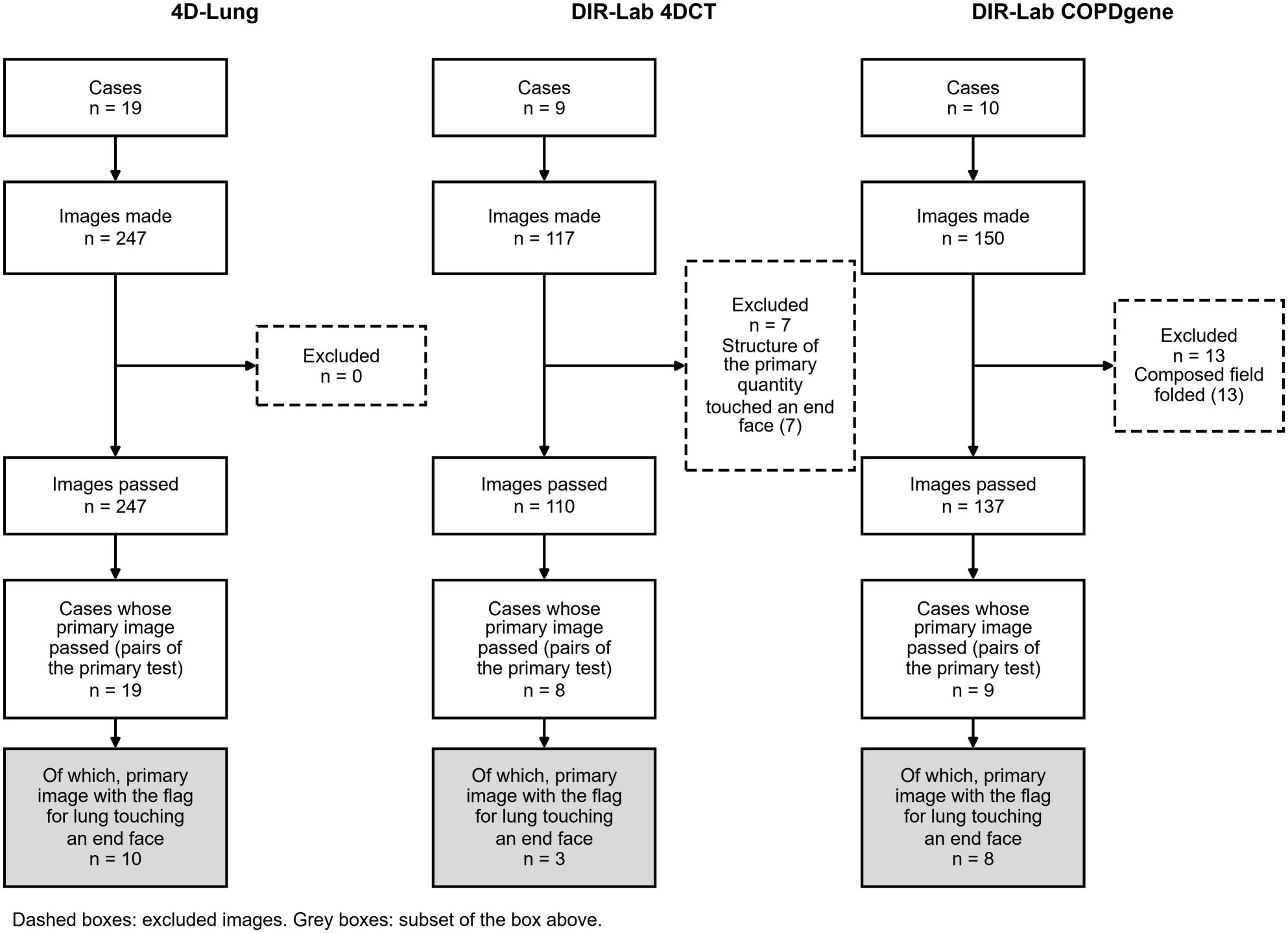
Cases and images. Each column represents one dataset (4D-Lung, DIR-Lab 4DCT, DIR-Lab COPDgene). Cases: 19, 9, 10. Images made: 247, 117, 150. Excluded: 0; 7 (Structure of the primary quantity touched an end face); 13 (Composed field folded). Images passed: 247, 110, 137. Cases whose primary image passed (pairs of the primary test): 19, 8, 9. Of which, primary image with the flag for lung touching an end face: 10, 3, 8. Dashed boxes: excluded images. Grey boxes: subset of the box above.

### Input diaphragm excursion

The median diaphragm excursion (expiration minus inspiration; positive when the diaphragm moved cranially at expiration) was 10.7 mm (minimum, −1.2; maximum, 17.8) in 4D-Lung, 10.2 mm (minimum, 5.0; maximum, 19.2) in DIR-Lab 4DCT and 31.6 mm (minimum, 10.0; maximum, 51.6) in DIR-Lab COPDgene.

### Primary test (Table 4, Fig. 3)

Whether the craniocaudal stretch of the heart was included in the primary image was determined by comparing the synthesised images without using measurements. The median magnitude of the difference in the cardiothoracic ratio between the images with and without the stretch was 0.0 percentage points in the 35 cases in which both images passed the exclusion checks; this was below the prespecified limit (0.5 percentage points). Under this rule, the primary image did not include the stretch.

**Figure 3.**
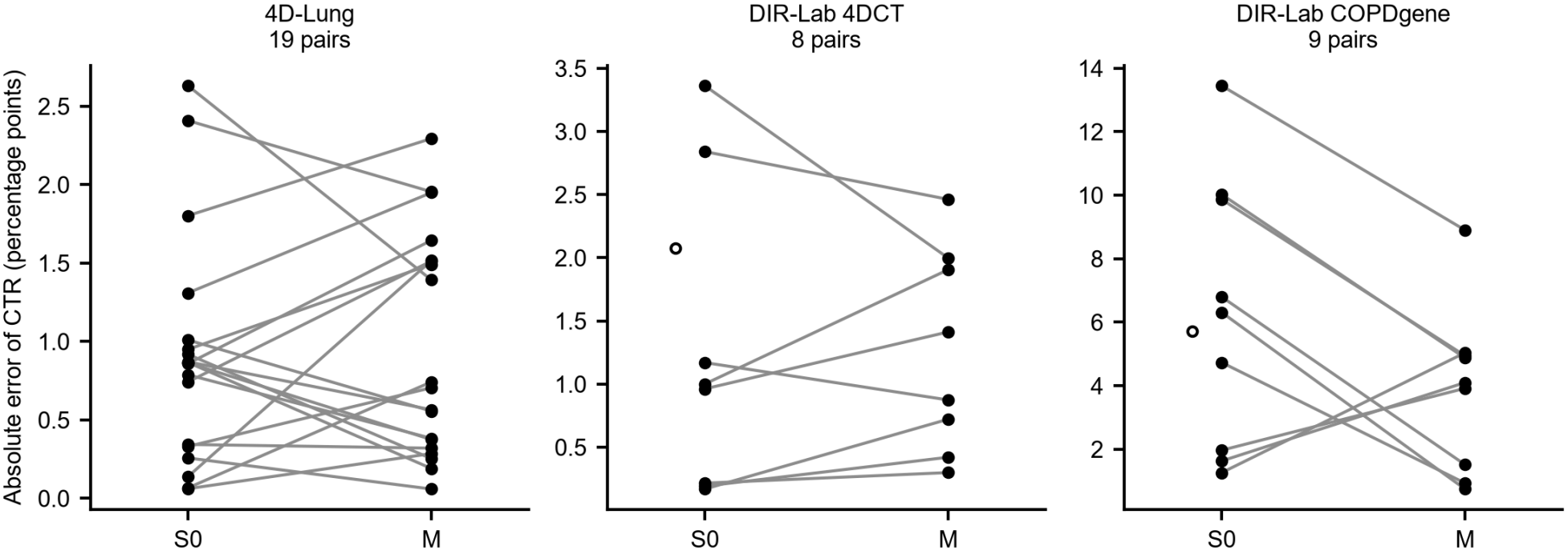
Error of the cardiothoracic ratio for the zero-displacement image and the primary image. Each panel shows one dataset. Each line connects the two values for one case. S0, the inspiratory image passed through the same tools with a zero-displacement field; M, the primary image. The error is the absolute difference in cardiothoracic ratio (CTR) between the image and the measured expiratory image of the same case, in percentage points. Open circles show the S0 values for cases whose primary image was excluded (one case each in DIR-Lab 4DCT and DIR-Lab COPDgene); these cases were not included in the primary test. The vertical scale differs between panels.

**Table 4.** Error of the cardiothoracic ratio: primary test and secondary reading. Percentage points. Median (minimum to maximum).

| (a) Primary test (two-sided Wilcoxon signed-rank test) |  |  |  |  |  |  |  |  |
| **Dataset** | **Pairs** | **Primary image: median error (min to max)** | **Zero-displacement image: median error (min to max)** | **Cases with smaller error for the primary image** | **Cases with smaller error for the zero-displacement image** | **Ties** | **P** | **Outcome** |
|---|---|---|---|---|---|---|---|---|
| 4D-Lung | 19 | 0.7047 (0.0591 to 2.2937) | 0.8636 (0.0612 to 2.6304) | 10 | 9 | 0 | 0.651 | Could not be shown |
| **Dataset** | **Pairs** | **Primary image: median error (min to max)** | **Zero-displacement image: median error (min to max)** | **Cases with smaller error for the primary image** | **Cases with smaller error for the zero-displacement image** | **Ties** | **P** | **Outcome** |
| DIR-Lab 4DCT | 8 | 1.1430 (0.2985 to 2.4624) | 0.9808 (0.1682 to 3.3622) | 3 | 5 | 0 | 0.742 | Could not be shown |
| DIR-Lab COPDgene | 9 | 4.0965 (0.7436 to 8.8999) | 6.3081 (1.2584 to 13.4457) | 6 | 3 | 0 | 0.055 | Could not be shown |
| (b) Secondary reading: primary image and image with the diaphragm displacement alone (no test) |  |  |  |  |  |  |  |  |
| **Dataset** | **Pairs** | **Primary image: median error (min to max)** | **Diaphragm displacement alone (S1): median error (min to max)** | **Cases with smaller error for the primary image** | **Cases with smaller error for S1** | **Ties** |  |  |
| 4D-Lung | 19 | 0.7047 (0.0591 to 2.2937) | 0.8370 (0.0596 to 3.6355) | 10 | 9 | 0 |  |  |
| DIR-Lab 4DCT | 8 | 1.1430 (0.2985 to 2.4624) | 1.1570 (0.0326 to 2.8407) | 3 | 5 | 0 |  |  |
| DIR-Lab COPDgene | 9 | 4.0965 (0.7436 to 8.8999) | 5.7622 (1.0283 to 13.0631) | 6 | 3 | 0 |  |  |

"Could not be shown": in this dataset, it could not be shown that the cardiothoracic ratio of the synthesised image is closer to measurement than when the inspiratory image is used unmodified.

In 4D-Lung, there were 19 pairs. The median error in the cardiothoracic ratio was 0.70 percentage points (minimum, 0.06; maximum, 2.29) for the primary image and 0.86 percentage points (minimum, 0.06; maximum, 2.63) for the zero-displacement image. The error of the primary image was smaller in 10 cases and that of the zero-displacement image in 9; no pair had equal errors (P = 0.651). In this dataset, it could not be shown that the cardiothoracic ratio of the synthesised image is closer to measurement than when the inspiratory image is used unmodified.

In DIR-Lab 4DCT, there were eight pairs. The median error in the cardiothoracic ratio was 1.14 percentage points (minimum, 0.30; maximum, 2.46) for the primary image and 0.98 percentage points (minimum, 0.17; maximum, 3.36) for the zero-displacement image. The error of the primary image was smaller in three cases, and that of the zero-displacement image was smaller in five; no pair had equal errors (P = 0.742). In this dataset, it could not be shown that the cardiothoracic ratio of the synthesised image is closer to measurement than when the inspiratory image is used unmodified.

In DIR-Lab COPDgene, there were nine pairs. The median error in the cardiothoracic ratio was 4.10 percentage points (minimum, 0.74; maximum, 8.90) for the primary image and 6.31 percentage points (minimum, 1.26; maximum, 13.45) for the zero-displacement image. The error of the primary image was smaller in six cases and that of the zero-displacement image in three; no pair had equal errors (P = 0.055). In this dataset, it could not be shown that the cardiothoracic ratio of the synthesised image is closer to measurement than when the inspiratory image is used unmodified.

No test was performed on the pooled datasets.

The Hodges–Lehmann estimates of the per-case difference in error (error of the zero-displacement image minus error of the primary image) were −0.05 (95% CI: −0.43 to 0.33), −0.09 (95% CI: −0.57 to 0.64) and 1.67 (95% CI: −1.95 to 5.22) percentage points for 4D-Lung, DIR-Lab 4DCT and DIR-Lab COPDgene, respectively. The CIs included zero in all three datasets (Supplementary Table S9; Supplementary Fig. S1). With the inspiratory cardiothoracic ratio multiplied by the literature ratios, the median errors were 0.51, 1.12 and 4.09 percentage points for the same datasets, respectively; the CIs for the difference from the primary image all included zero (Supplementary Table S18).

### Secondary readings and secondary quantities

Secondary readings and quantities were not used for the decision, and no test was applied to them.

The errors in the cardiothoracic ratio for the primary image and the image with the diaphragm component alone (S1) are listed in Table 4. The errors for the primary image and the image obtained by adding only the group mean are shown in Supplementary Table S10.

The errors in the transverse cardiac diameter, inner thoracic diameter, lateral positions of the heart borders, craniocaudal position of the heart and ratio of diaphragm excursion between anterior and posterior positions are given in Supplementary Table S12 for the primary image, S1 and the zero-displacement image. The ratio of diaphragm excursion between the anterior and posterior positions could not be obtained in any case for the zero-displacement image because of a prespecified condition (the side on which the excursion at the anterior position was less than 2 mm was not evaluated).

To assess contour shape, the heart shadows on the primary image and S1 were compared (Supplementary Table S13).

### Sensitivity analyses and the record by component

In the analysis restricted to cases without a flag for the lung touching an end face (added when the plan was amended), the numbers of pairs were nine, five and one for 4D-Lung, DIR-Lab 4DCT and DIR-Lab COPDgene, respectively. In 4D-Lung, P = 0.910. In this dataset, it could not be shown that the cardiothoracic ratio of the synthesised image is closer to measurement than when the inspiratory image is used unmodified. In the other two datasets, there were five pairs or fewer, and no tests were performed. The per-case values are presented in Supplementary Table S14.

The analyses excluding cases with a field-of-view flag, the errors of the images with components added one at a time, and the cardiothoracic ratio errors for the sensitivity images are presented in Supplementary Tables S15, S11 and S16 (see also Supplementary Table S6). After cases with a field-of-view flag were excluded, every test performed yielded the same registered outcome.

### Radiograph records and the form of the components (Table 5)

This analysis did not involve either a comparison of images with measurements or the use of test data. It examined the form of the components using radiograph records from a different population and was not prespecified. Before the values were observed, it was decided that the components and values of the displacement field would not change, regardless of the results. The directions were specified before the script was run. However, for the first relation, the sign of the slope of a line through the origin had already been seen in the analysis for another report.

**Table 5.** Radiograph records of a different population.

| (a) Change from inspiration to expiration (mm on the detector; expiration minus inspiration; positive caudally) |  |  |  |
| **Quantity** | **n** | **Mean** | **Spread** |
|---|---|---|---|
| Height of the lung apex relative to the fourth thoracic vertebra | 90 | −0.15 | 95% CI: −1.07 to 0.77 |
| Craniocaudal length of the lung (mean of left and right) | 90 | −50.50 | SD: 14.06 |
| Height of the heart border relative to the fourth thoracic vertebra (mean of left and right) | 90 | −29.00 | SD: 11.66 |
| (b) Relationship with the diaphragm excursion on radiographs |  |  |  |
| **Quantity** | **n** | **Correlation coefficient** | **Slope (95% CI)** |
| Change in inner thoracic diameter | 90 | −0.192 | −0.202 (−0.421 to 0.017) |
| Change in transverse cardiac diameter | 90 | −0.143 | −0.081 (−0.200 to 0.038) |
| Change in the height of the heart border | 90 | 0.846 | 0.681 (0.590 to 0.772) |

CI, confidence interval; SD, standard deviation.

In 90 individuals, the mean change in the height of the lung apex was −0.15 mm (95% CI: −1.07 to 0.77), and the lung apex could not be said to have moved with respiration relative to the fourth thoracic vertebra. The mean change in the craniocaudal length of the lung was −50.50 mm (standard deviation [SD]: 14.06), averaged over the left and right sides, and the mean change in the height of the heart border was −29.00 mm (SD: 11.66), averaged over the left and right sides.

On the radiographs, a relationship between the change in inner thoracic diameter and diaphragm excursion could not be shown (correlation coefficient, r = −0.192; slope: −0.202, 95% CI: −0.421 to 0.017). The values for one individual lay far from those for the others and were not excluded. A relationship between the change in transverse cardiac diameter and the diaphragm excursion could not be shown either (r = −0.143; slope: −0.081, 95% CI: −0.200 to 0.038). Changes in the height of the heart border were associated with diaphragm excursion on the radiographs (r = 0.846; slope: 0.681, 95% CI: 0.590 to 0.772). The direction of this relationship was consistent with that of the component for craniocaudal displacement of the heart. However, points on the heart border are defined by their lateral positions, and their craniocaudal positions are poorly determined. When the diaphragm excursion was re-referenced to the lung apex, the findings were unchanged.

## Discussion

This report tested, using synthesised images, whether values measured component by component in the literature, when combined in an individual’s image, could reproduce a quantity measured on the frontal projection. The synthesised images were not generated from the inspiratory CT alone. The synthesis was conditional on one value derived from the individual’s measured expiration: the diaphragm excursion. Only the cardiothoracic ratio was tested. The primary test was performed on 36 pairs from the 38 cases. In each of the three public datasets, the cardiothoracic ratio of the synthesised image could not be shown to be closer to the measured value than that of the unmodified inspiratory image.

The magnitude of the error when the inspiratory image was used unmodified varied between the datasets (Table 4). In the two datasets acquired during quiet breathing, the median was below one percentage point, and the scope for reduction was small. The CIs for the per-case differences in error all included zero (Results; Supplementary Table S9). "Could not be shown" does not show that the cardiothoracic ratio of the synthesised image equals that of the inspiratory image. Given the few pairs, this result establishes neither that images synthesised using the literature values have an effect nor that they have none.

The three datasets differed in more than the depth of breathing: the subjects (Table 1), the category of literature values applied, the tube current of the expiratory images, and the number of primary images carrying the flag for the lung touching an end face. The differences between the datasets cannot be attributed to any one of these factors.

We describe the possible reasons for these results in relation to the four assumptions listed in the Introduction. None of these assumptions was tested individually using the data in this study, and their contributions could not be separated.

The first assumption is that the values can be used across individuals and conditions. The subjects, body positions and breathing conditions in the source reports differed from those in all three datasets. Some source reports state that because interindividual variation is large, the coefficients should be determined for each individual [9, 11, 12]. Table 3 shows whether the values and choices are independent of the test data. For the craniocaudal components, the values and choices were determined without seeing the data of the 19 individuals in 4D-Lung. This dataset was acquired during quiet breathing, for which the literature values changed the cardiothoracic ratio by about 1% by construction. Therefore, the primary test in this dataset assessed an image with predominantly craniocaudal and anterior-posterior components.

The second assumption is that the quantity measured for an individual determines the magnitude of the remaining components. The primary image changed the thoracic width and transverse cardiac diameter by fixed ratios for each category, independently of diaphragm excursion. Within each category, the same ratio was applied even to individuals with a small excursion. These two transverse quantities determine the cardiothoracic ratio. One possible explanation for the findings is that the magnitude of an individual’s transverse changes is not captured by fixed ratios. On radiographs of a different population (90 healthy volunteers), the change in the height of the heart border was associated with diaphragm excursion, whereas neither the change in inner thoracic diameter nor the change in transverse cardiac diameter could be shown to be associated with diaphragm excursion (Table 5). Therefore, these records do not provide grounds for setting the two transverse quantities using a linear function of diaphragm excursion. This analysis, however, involved neither a comparison of images with measurements nor the use of test data, and it was not prespecified.

The third assumption is that the components measured separately can be combined into a single deformation. Our field moves the heart by craniocaudal displacement and lateral widening and does not include rotation. The heart has been reported to rotate and deform in addition to translating [9, 12]. The field around the heart has regions determined by the construction and not by the literature values. In the columns containing the heart, the abdomen below the heart also moves by the same amount as the lower end of the heart. Where the lung slides along the chest wall, the field is an approximation by construction.

The fourth assumption is that a field built from a limited set of components reproduces the quantity on the projection. The primary test examined this using the quantity measured on the projection itself. Because the cardiothoracic ratio is determined by the outermost positions of the contours of the heart and thorax, it also depends on the deformation in regions that have not been measured as components.

An earlier study that used a model of predetermined form [30] measured the magnitude of each component in an individual’s fluoroscopic images. We measured only one input quantity: diaphragm excursion. Our field included cardiac components (craniocaudal displacement and lateral widening). The same type of data, paired breath-hold CT at inspiration and expiration, was used in an earlier report [31] to build the field, whereas we used these data only to measure the diaphragm excursion and as the comparator.

According to a review that classifies models, including cross-population models [17], our model corresponds to a linear model with one surrogate whose parameters are set from values measured across individuals. As an example of this form, the review cites a report that expressed the craniocaudal position of the heart as a linear function of the diaphragm position [8]. We extended this form to a field over the entire chest, created images, and tested them using a preregistered quantity on the frontal projection. The authors of the review stated that cross-population models are unlikely to be as accurate as subject-specific models [17].

None of the reports of image-synthesis methods cited here [13, 14, 18–37] tested a quantity measured on frontal projections of synthesised images. Further reports were sought using search queries and by tracing references (Supplementary Methods). Three reports whose full texts could not be obtained were not examined.

In a related study [47], the same authors measured, on supine chest radiographs of healthy volunteers, the difference in cardiothoracic ratio between maximal inspiration and quiet expiration, and compared corrections for estimating the expiratory value from the inspiratory value. This study examined, using images synthesised from publicly available CT, whether the cardiothoracic ratio of the synthesised image was closer to the value measured at expiration than that of the unmodified inspiratory image. The results of this study neither support nor refute those of the related study [47]. The primary tests yielded the outcome "could not be shown" in all three datasets, and there were few pairs. The data also differed; we compared images synthesised from public CT with the measured expiratory CT of the same individual rather than with human radiographs. The breathing conditions differed in two of the three datasets, namely those acquired during quiet breathing. The primary image was generated from the individual’s diaphragm excursion and literature values, and not from the data or coefficients of [47].

In addition to the primary image, we tabulated the errors for the image with the diaphragm component alone and for the image obtained by adding only the group mean of the measured change in the other cases in each dataset. The median errors are presented in Table 4 and Supplementary Table S10. The image with the smallest median error was the primary image for 4D-Lung and DIR-Lab COPDgene and the unmodified inspiratory image for DIR-Lab 4DCT. These comparisons were not used in decision-making, and no tests were performed. These data do not establish whether a field of layered components brings the cardiothoracic ratio closer to the measurement than adding only the group mean. Compared with multiplying by the ratios directly, making the image could not be said to bring the cardiothoracic ratio either closer to or farther from measurement. It remains unclear whether a more complex deformation model improves the accuracy of the target quantity in the projection.

Earlier methods were validated mainly within the lungs. We tested with the very quantity that is measured on the image and used. We did not compare, on the same images, agreement within the lungs with agreement in the quantity measured on the frontal projection; therefore, whether the two diverge cannot be determined from this study.

This study has several strengths. A primary quantity and a decision rule were registered before any synthesised image was created. The quantities of the zero-displacement image were identical to the values measured directly on the inspiratory image in all 38 cases. The number of images excluded and the reasons for their exclusion were reported. The tools, the registered plans and the list of excluded images are made public (https://doi.org/10.5281/zenodo.25622983) [45, 46].

This study had some limitations. First, diaphragm excursion was obtained from the measured expiratory CT. The agreement of the craniocaudal position of the diaphragm between the synthesised and measured images is a consequence of the construction, not an independent finding, so the position was not evaluated. The definition of the input (the mean of the left and right lung base surfaces) differs from the definition in the original report on the ratio of the displacement of the heart (the displacement of the dome of the right hemidiaphragm).

Second, the values for the thoracic width and transverse cardiac diameter are ratios of diameters on axial images, not quantities on frontal projections, and the value for the width is the ratio of the maximum transverse diameter of the lungs. No value for a change in transverse cardiac diameter was assigned in the two datasets acquired during quiet breathing. As described above, these values were applied as fixed ratios, the conditions of the source reports differed from those of the datasets, and the values were selected after the measured values had been seen.

Third, as described above, regions of the field around the heart are determined by the construction.

Fourth, the number of cases was small (Table 4) and the test was performed once per dataset. The 20 excluded images may have disproportionately represented cases with a large diaphragm excursion. The exclusion rules and the construction of the images were amended once before the full run, after we had seen which cases were excluded and for which reason. In all three datasets, some primary images included in the primary test were flagged for the lung touching an end face (Results). When the analysis was restricted to cases without a flag, the test could not be performed for DIR-Lab 4DCT or DIR-Lab COPDgene. The expiratory images of DIR-Lab COPDgene were acquired with one-quarter of the tube current of the inspiratory images [38]; therefore, the noise of the synthesised and measured images does not match. The 50% phase of 4D-Lung was not necessarily the phase of maximal expiration. In one case, the reference vertebra label was placed on different vertebrae in the two phases (Supplementary Methods).

Fifth, the radiograph records comprised quantities measured on radiographs of a different population (healthy volunteers) and not three-dimensional quantities. Magnification was not corrected, and only two respiratory phases were observed.

Sixth, the left diaphragm surface was selected using the spleen mask alone, so the left dome and anterior and posterior positions depend on that mask. In a check added after registration, other selections changed the inspiratory left dome height by >5 mm in 7 of 38 cases (11 with the stomach added), and in 38 of 76 inspected sections, posterior points with liver or spleen visible were not selected (Supplementary Table S20). Right-sided quantities were unchanged; diaphragm excursion, heart displacement and thoracic width do not use this surface.

With expiratory images synthesised from the individual’s diaphragm excursion and literature values, the cardiothoracic ratio of the synthesised image could not be shown to be closer to the measured value than that of the unmodified inspiratory image. To test in more cases whether synthesised images are closer to measurement than inspiratory images, paired inspiratory and expiratory CT scans in which the chest is not cut off at the ends of the image are needed.

## Data availability

The CT images analysed in this study are publicly available: 4D-Lung from The Cancer Imaging Archive (https://doi.org/10.7937/K9/TCIA.2016.ELN8YGLE) and the DIR-Lab 4DCT and DIR-Lab COPDgene datasets from DIR-Lab (https://med.emory.edu/departments/radiation-oncology/research-laboratories/deformable-image-registration/) after a request through the form at that site. The per-case quantities, aggregated tables and the list of excluded images generated in this study are available at Zenodo (https://doi.org/10.5281/zenodo.25622983). The outputs of the two tools used to check the selection of the diaphragm surface (Supplementary Table S20) are not included. The CT images, masks and synthesised images are not redistributed. The radiograph records are not publicly available; the reasons and the conditions for access are given in [47].

## Code availability

The tools used for image synthesis, projection, measurement and analysis are available at Zenodo (https://doi.org/10.5281/zenodo.25622983) under the MIT licence.

## Acknowledgements

We would like to thank Editage (www.editage.jp) for English language editing.

## Author contributions

T.I. conceived and supervised the study, directed and reviewed the work of the language models, ran the tools on public data, inspected flagged images and revised the manuscript. T.My. acquired the radiographs. R.F. and T.Ma. made the measurements on the radiographs. T.T. and M.A. contributed to the interpretation of the results. All authors reviewed the manuscript.

## Supplementary Information

## Supplementary Methods

### Study design

This report is a test of a method of image synthesis, using public CT. Of the inspiratory and expiratory CT of the same person, an expiratory image was synthesised from the inspiratory CT with a displacement field, and the cardiothoracic ratio measured on its frontal projection was compared with the value measured with the same tools on the measured expiratory CT of the same person. The synthesised image uses one number derived from the person’s measured expiration, the diaphragm excursion. The primary quantity, the decision rule, the sentence to be written for each outcome and the exclusion criteria were registered before any synthesised image was made and were amended once before the run on all cases (see "Registration and changes from the plan").

Neither the authors nor any model session saw the comparison between synthesised images and measurement until the run on all cases was finished. The values on the measured side (cardiothoracic ratio, transverse cardiac diameter, thoracic width and heart borders) had already been seen, before registration, by the session that wrote the tools, the session that wrote the plan and the principal investigator. The session that selected the literature values had also seen, for the breath-hold data, the mean change in transverse cardiac diameter, a coefficient for the width and the range of diaphragm excursion. The literature was collected and read after the values measured on the public data had been obtained. What was decided when, and what had been seen by then, is shown in Supplementary Table S4.

### Datasets

Three public datasets were used (Table 1).

The COPDgene data of DIR-Lab (hereafter DIR-Lab COPDgene) are 10 pairs of inspiratory and expiratory breath-hold CT, randomly selected from the cases of a genetic study of chronic obstructive pulmonary disease [38]. According to the original report, the patients were supine, inspiration was a breath-hold at maximum-effort inspiration, expiration was a breath-hold at normal end-expiration, and the expiratory images were acquired with one quarter of the tube current of the inspiratory images.

The 4DCT data of DIR-Lab (hereafter DIR-Lab 4DCT) are 10 cases of patients with oesophageal or lung cancer who underwent treatment-planning 4D-CT [39, 40]. The images were acquired during normal quiet breathing, and we used T00 (the maximum inhalation phase) and T50 (the maximum exhalation phase). The patients were supine (the report of five of the cases states this for the 10 patients). One case in which the region outside the reconstruction circle was filled was excluded, and 9 cases were used.

4D-Lung is 4D-CT of 20 patients with locally advanced non-small cell lung cancer [41, 42]. The original report states that audio-visual guidance of breathing was used. For each person we used the 0 % phase (end of inspiration in the original report) and the 50 % phase of the first session. One person without series labelled as the 0 % and 50 % phases in the first session was excluded before any image was opened, and 19 persons were used. The original report does not state the body position; according to the headers of the distributed images, all 38 selected phases were head-first supine.

The two 4D-CT datasets are images of cancer patients and include persons with large tumours. The original report of 4D-Lung states that sorting artefacts between phases are frequent, and some persons have markers or metal.

To assign the literature values, the datasets were divided into two categories. A dataset was assigned to the "deep" category if its original report describes the breathing at acquisition of the inspiratory image, as a breath-hold instruction, with a word corresponding to "maximum", and to the "quiet" category otherwise. The name of a phase among images sorted within the breathing cycle ("the maximum inhalation phase") was not counted as such a word. Under this rule DIR-Lab COPDgene was in the deep category, and DIR-Lab 4DCT and 4D-Lung were in the quiet category.

### Segmentation

Masks of the five lung lobes, heart, liver, stomach, spleen, trachea, aorta, vertebrae and ribs were made from the inspiratory and expiratory CT with TotalSegmentator [44]. For 4D-Lung (19 persons, 38 phases), the run is recorded: version 2.17.0, the default task, without the option for the fast model; 117 masks were produced for each of the 38 phases. For DIR-Lab 4DCT and DIR-Lab COPDgene, the version and the options are not recorded; 117 masks exist for each phase, the same number as the default task produces, and that these masks were made with version 2.17.0 is inferred from their creation dates. The heart is the single structure named heart. The other structures used were the trachea, the five lung lobes, the vertebrae (the eighth thoracic vertebra as the reference, and the fourth in the exclusion criteria of 4D-Lung), the twelve ribs on each side, the liver, the spleen, the stomach, and the aorta (only for the heights in a sensitivity image). For the heart mask, components of at least 20 % of the size of the largest component were kept, and the part cranial to 20 mm caudal of the tracheal bifurcation (the most caudal slice of the trachea mask) was removed (hereafter, "the heart mask" refers to this trimmed mask unless stated otherwise). For a case with an empty trachea mask, the caudal 75 % of the craniocaudal extent of the heart was to be kept instead, with a flag. Because segmentation was automatic, errors in the masks enter the quantities of both the synthesised and the measured images. The authors of the tool report failure cases in which neighbouring vertebrae or neighbouring ribs were confused [44]. After the primary test, the labels of the eighth thoracic vertebra and of the ribs were checked with a tool, from the existing masks and without new segmentation. The method, the thresholds and the handling of each outcome were fixed before the values were seen. For each case, the craniocaudal position of the centroid of the label of the eighth thoracic vertebra was compared between the two phases, in the coordinates of the images where the two phases shared a grid, and relative to the most cranial position of the lungs where the lungs did not touch the cranial end face; a case was flagged if either difference exceeded half the spacing between the centroids of adjacent vertebrae. For each phase, in the band used for the inner thoracic diameter, the transverse width of the lungs was compared with the width between the inner margins of the ribs, both taken with the same statistic; a phase was flagged if the lungs were wider by more than 5 mm. One of 38 cases was flagged for the vertebra (DIR-Lab 4DCT) and 2 of 76 phases for the ribs (one in 4D-Lung, one in DIR-Lab 4DCT); every case and phase could be judged. The flagged images were inspected by eye by the principal investigator, with the answers fixed in advance. In the one case, the label of the eighth thoracic vertebra was on different vertebrae in the two phases. This case was among the 8 pairs of the primary test in that dataset. In the two phases, the rib labels were on the ribs. No case was excluded and no analysis was repeated. A shift of the labels in the same direction in both phases is not detected by this check. The check of the masks covered whether each label could be read, was not empty, was on the same grid as the CT, and touched an end face.

### Input: diaphragm excursion

The only number that enters the synthesis from the person’s measured expiration is the diaphragm excursion. The lung base surface (the height of the most caudal lung voxel at each left-right and anterior-posterior position) was averaged over all positions containing lung, the height of the centroid of the eighth thoracic vertebra was subtracted, and the difference of this value between the two phases (expiration minus inspiration; positive when the diaphragm moves cranially at expiration) was taken as the diaphragm excursion. A tool computes it from the masks. From the inspiratory side, the inspiratory CT and its masks were used.

### Displacement field

The CT and the masks were warped at once with the same field. Inside the thoracic cavity the field has craniocaudal and transverse components; outside it (ribs, vertebrae and body wall) only the component for the thoracic width was applied, with no craniocaudal displacement. The inside of the thoracic cavity was defined, slice by slice, as the convex hull of the union of the masks of the lungs, heart, liver, stomach, spleen and trachea, from which the neighbourhood of the bone masks (within the smallest integer number of millimetres that is at least twice the in-plane voxel size of the case) was removed. The organs were aligned craniocaudally over a width of four slice thicknesses, and slices caudal to the most caudal slice containing an organ were given the shape of that slice.

The components and values are shown in Table 2. There are four craniocaudal components. (Cranial displacement of the diaphragm.) The displacement is the product of a magnitude at each left-right and anterior-posterior position and a profile that depends on height only. On each side, the profile is 1 caudal to the dome of the diaphragm, decreases linearly from the dome to the lung apex, and is 0 at and cranial to the apex. The dome is the mean of the top 1 percentile of the heights of the diaphragm surface (the part of the lung base that has the liver, on the right, or the spleen, on the left, within 15 mm below it). For a side without such a surface the dome of the other side was to be used, and if neither side had one, the median height of the lung base of that side. The stomach mask was not used. The left dome is therefore the highest part of the lung base directly above the spleen mask and is not necessarily the dome of the left hemidiaphragm. In one of the 38 cases, the left side had no such surface and the right dome was used for the left side (record of the synthesis). Left and right were separated at the left-right position of the centroid of the eighth thoracic vertebra. With this profile, in columns where the lung base lies above the dome (above the heart and great vessels, and at the margin of the apex), the displacement of the lung base is smaller than the magnitude at that position.

(Anterior-posterior ratio.) On each side, two positions were set on the diaphragm surface: midway between the dome and the anterior edge (the anterior position) and midway between the dome and the posterior edge (the posterior position). The edges are the anterior and posterior ends of the diaphragm surface of that side; on the left, these are the ends of the columns directly above the spleen mask. The weight was 1 anterior to the anterior position, the value of the ratio (posterior divided by anterior) posterior to the posterior position, and linear in between. The ratio was 2.07, with sensitivity values of 1.60 and 2.52; it is the median of the representative values of four reports [4, 5, 6, 7]. No mediolateral ratio was applied.

The magnitude of the field combining the diaphragm displacement and the anterior-posterior ratio was solved so that, in the field after the replacement at the heart described below, the mean displacement of the lung base surface over all columns containing lung equals the person’s diaphragm excursion.

(Craniocaudal displacement of the heart.) The centre of the heart was displaced cranially by the diaphragm excursion multiplied by a ratio. The ratio was 0.40, with sensitivity values of 0.28 and 0.56 [9].

(Craniocaudal stretch of the heart.) The displacement of points within the heart was increased or decreased in proportion to their craniocaudal distance from the centre, so that the difference over the whole craniocaudal length of the heart equals the diaphragm excursion multiplied by a ratio. Images were made with the ratio at both 0 and 0.30, and which of them became the primary image was decided by the rule below. The value 0.30 is the difference between the slopes of the upper and lower borders of the heart against the diaphragm position (0.62 and 0.92) [8]; a report on the outline of the pericardial sac was cited in support of the direction [10]. This value is a difference of slopes reported within the range of quiet breathing in healthy volunteers, with large standard deviations.

In the columns containing the heart, the craniocaudal displacement was replaced with the value of the heart components. In columns with at least one voxel of the heart mask (hereafter, footprint columns), the value of the heart components was used within the craniocaudal extent of the heart, a constant value equal to that at the lower end was used caudal to the lower end, and cranial to the upper end the field was joined to the value of the diaphragm components over a certain width with a cosine profile. The footprint columns were joined to the surrounding field with a cosine weight that is 1 at a left-right and anterior-posterior distance of 0 and 0 at 20 mm. The width of the join cranial to the upper end was the smallest value (in steps of 5 mm, up to 400 mm) for which the craniocaudal stretch factor of the field (1 plus the craniocaudal gradient of the craniocaudal displacement) is between 0.2 and 1.8 everywhere and the field does not fold between adjacent voxels; it was determined for each image. Images for which no value satisfied this were excluded. The same limits were applied to the images without the heart components. The numbers 0.2 and 1.8, 20 mm and four slice thicknesses were determined only from the way the warping tool solves the field and from synthetic volumes; neither measurement nor any quantity of a synthesised image was seen.

The transverse components were defined by the resulting shape: in the synthesised image, the thoracic width is a fixed ratio of that at inspiration, and the transverse cardiac diameter is a fixed ratio of that at inspiration. Neither ratio is tied to the diaphragm excursion. In the deep category, the thoracic width was multiplied by 0.95 and the transverse cardiac diameter by 1.05 (expiration divided by inspiration for the maximum transverse diameter of the lungs and for the transverse cardiac diameter) [3]. In the quiet category, the thoracic width was multiplied by 1/1.01 (the transverse diameter during quiet breathing; the three age groups were averaged with weights by group size and rounded to two decimal places) [7], and the transverse cardiac diameter by 1.00 (no widening). No value was assigned to the transverse cardiac diameter during quiet breathing. For the thoracic width, the whole body (wall and contents) was scaled left-right by the fixed ratio about the median left-right position of the voxels of the vertebra masks. For the lateral widening of the heart, the heart was scaled left-right by (ratio for the transverse cardiac diameter divided by ratio for the thoracic width) about the median left-right position of the voxels of the heart mask (the whole mask before trimming), returning to 0 with a cosine profile at 30 mm from the same mask. Inside the thoracic cavity the components were composed in the order lateral widening of the heart, craniocaudal, thoracic width; outside it, only the thoracic width was applied. Images for which the stretch factor of the transverse field was not between 0.2 and 1.8 were excluded.

By construction, the literature values change the cardiothoracic ratio by a factor of about 1.11 in the deep category and by about 1 % in the quiet category.

### Warping

The warping tool takes the field and warps the CT and the masks at once with the same field. The output is on the same grid as the input. The inverse of the craniocaudal field was solved column by column with one-dimensional bisection along the craniocaudal direction, and images with a residual exceeding 0.01 mm were excluded as "not solvable". Where values were taken from outside the input, the output was filled with a CT value of −1024.

### Images

The set of images was fixed at registration and was not extended after seeing results. The image obtained by passing the inspiratory CT through the same tools with a zero displacement field (hereafter, the zero-displacement image) was the comparator in the primary test. The primary image contains the diaphragm displacement, the anterior-posterior ratio, the craniocaudal displacement of the heart, the thoracic width and the lateral widening of the heart. As a record by component, we made the image with the diaphragm displacement alone (an image that uses no literature value), the image with the anterior-posterior ratio added, the image with the craniocaudal displacement of the heart further added, and the image with the craniocaudal stretch of the heart (0.30) further added. As sensitivity images, we made four images in which the anterior-posterior ratio or the ratio for the displacement of the heart of the primary image was replaced, one at a time, with a sensitivity value; an image with the ratio for the transverse cardiac diameter set to 1.00 in the deep category; an image with the deep-category values applied to all datasets; an image with height-dependent values for the thoracic width in DIR-Lab COPDgene; and an image with the thoracic width set by a coefficient derived from DIR-Lab COPDgene (an image that is not independent of the test data). The list of images and the construction of the sensitivity images are given in Supplementary Table S2.

Whether the craniocaudal stretch of the heart enters the primary image was decided by the following rule. The primary image is made with the stretch ratio at both 0 and 0.30, and for each case the magnitude of the difference in cardiothoracic ratio between the two images is computed. If the median over all cases of the three datasets combined is below 0.5 percentage points, the primary image is the image without the stretch; if it is 0.5 percentage points or more, it is the image with the stretch. Only a comparison between synthesised images is used, and measurement is not used. The decision was made once, by a tool.

### Frontal projection and quantities evaluated

The frontal projection and the quantities were computed from both the synthesised images and the measured expiratory images with the same tools, the same versions and the same arguments.

The projection is a diverging projection from a point source, with the source anterior to the body and the detector posterior. The source-to-detector distance is 1000 mm in all cases, the detector is 20 mm behind the most dorsal surface of the body, and the detector is 430 × 430 mm with a pixel size of 0.4 mm; the step along each ray is 1 mm. The distance from the source to the body differs between cases. The centres of the source and the detector are set at the left-right and craniocaudal position of the centroid of the body (voxels with a CT value above −300), and the position of the detector is set from the most dorsal point of the body. The shadows used for the quantities are binary projections of the masks along the same rays (pixels in which the maximum along the ray exceeds 0.5). An image for viewing was made by converting the CT values to linear attenuation coefficients (0.019 mm⁻¹ × (1 + CT value/1000), set to 0 when negative) and summing along the rays; it is not used for the quantities.

The primary quantity is the cardiothoracic ratio; it is the only quantity used for the decision. The transverse cardiac diameter on the projection was divided by the inner thoracic diameter on the projection. The transverse cardiac diameter is the distance between the left and right ends of the projection of the heart mask. The inner thoracic diameter is the width between the inner margins of the ribs, measured in the volume in a band of 20 mm above and below the centroid of the eighth thoracic vertebra and converted to the value on the projection by the magnification at that depth (the source-to-detector distance divided by the distance from the source to that depth). It was not measured from the outline of the projected shadow.

There are six secondary quantities: the transverse cardiac diameter, the inner thoracic diameter, and the left-right positions of the right and left heart borders (quantities on the projection); the craniocaudal position of the heart (the craniocaudal position of the centroid of the heart mask minus that of the centroid of the eighth thoracic vertebra); the ratio of diaphragm excursion between anterior-posterior positions (the excursion at the posterior position divided by that at the anterior position; the positions are the same two positions as for the anterior-posterior ratio component, the height is the mean over the columns of the surface within a radius of 5 mm of the position, and the two sides are averaged; a side on which the excursion at the anterior position is less than 2 mm is not evaluated, and when only one side could be evaluated its value was used with a flag); and the shape of the contours (for the heart shadow and the left and right lung shadows on the frontal projection, the synthesised image and the measured expiratory image were overlaid by translating the projected point of the centroid of the eighth thoracic vertebra, without rotation, and the overlap of the shadows, as the Dice coefficient, and the mean and 95th percentile of the distance between contours were computed; a shadow is a binary image obtained by projecting the mask onto the detector with the same geometry).

The craniocaudal position of the diaphragm itself was not evaluated. Because the diaphragm excursion is an input, its agreement is a consequence of the construction.

The error was defined, for each case, as the magnitude of the difference between the quantity of the synthesised image and that of the measured expiratory image. No test was applied to the secondary quantities, and no threshold for agreement was set.

By the way it is measured, the ratio of diaphragm excursion between anterior-posterior positions comes out slightly smaller than the ratio that was applied (in synthetic volumes checked by the verifying session on 4 December 2026, with the anterior-posterior ratio 2.07: −1.8, −2.8 and −5.4 % when the two positions were 90, 60 and 30 mm apart). This quantity is measured only in columns that have the liver or the spleen immediately below, which is a different set of columns from the surface used for the diaphragm excursion (all columns containing lung). On the left, these are the columns above the spleen mask. The errors of this quantity (Supplementary Table S12) are specific to this way of measuring; they were not tested and are not read as showing whether the anterior-posterior component agrees with measurement. Of the shape of the contours, the quantities for the lung shadows include a consequence of entering the diaphragm excursion. We therefore decided not to read, as a result, the difference from the zero-displacement image for the lung shadows, and to limit the reading of the shape of the contours to the comparison, for the heart shadow, between the primary image and the image with the diaphragm displacement alone.

Regions filled because values were taken from outside the input are treated as outside the body and can therefore move the centre of the projection and the position of the detector. In synthetic volumes (fill up to 60 mm, a left-right offset of the abdomen up to 40 mm and a dorsal protrusion up to 30 mm), the difference in the primary quantity was at most 0.12 percentage points in the output of the measuring tool (one pixel of the cardiac width). The shapes of the synthetic volumes were chosen by the session that wrote the tool, and there was only one grid, 1.0 × 1.0 × 2.5 mm. The thickness of the fill in the real cases was not examined.

### Comparators and decision rule

In the primary test, the error of the cardiothoracic ratio of the primary image was compared with that of the zero-displacement image, paired by case. The Wilcoxon signed-rank test (two-sided, 5 %) was done once per dataset, three times in total. No test pooling the three datasets was done. The sentence to be written for each outcome was fixed at registration (Supplementary Table S2). If the test shows a difference and the median error is smaller for the primary image, we write "In this dataset, the cardiothoracic ratio of the synthesised image was closer to the measured expiration than when the inspiratory image is used unmodified"; if a difference cannot be stated, "In this dataset, it could not be shown that the cardiothoracic ratio of the synthesised image is closer to measurement than when the inspiratory image is used unmodified"; and if the test shows a difference and the median error is larger for the primary image, "In this dataset, the cardiothoracic ratio of the synthesised image was farther from measurement than when the inspiratory image is used unmodified". No absolute margin for stating agreement was set.

The secondary readings were to be reported in tables without assigning a category: the paired comparison of errors between the primary image and the image with the diaphragm displacement alone; the paired comparison of errors between the primary image and "adding the group mean only" (no image is made; the mean measured change of the other cases of the same dataset, excluding the case itself, is added to the quantity measured on the inspiratory image of the case); the errors of the images with components added one at a time; the errors of the cardiothoracic ratio of the sensitivity images; and the errors of the secondary quantities.

As a sensitivity analysis, the same comparison as in the primary test was also made only in cases whose primary image did not carry the flag for lung touching an end face (see the next section). The same test was done in datasets with 6 or more pairs, and only the numbers and values were reported in datasets with 5 or fewer. This analysis was added when the plan was amended.

### Exclusion criteria and flagged cases

The following cases and images were excluded: cases in which the diaphragm excursion could not be obtained; images for which no width of the join above the heart satisfied the limits; images for which the stretch factor of the craniocaudal or transverse field was outside the limits; images that the warping tool reported as "folded" or "not solvable"; and images in which, within the region of the output where values were taken from outside the input, dilated by one voxel, there was at least one voxel of the mask of a structure that enters the measurement of the primary quantity (the heart, the ribs at the level of the eighth thoracic vertebra, the eighth thoracic vertebra and the trachea). The numbers of and reasons for exclusions were reported, and no image was restored after seeing values. For a case without a diaphragm surface on either side, the images containing the anterior-posterior ratio were not to be made.

Images in which only voxels of the five lung lobes lay near points where values were taken from outside the input were not excluded; they were given the flag for lung touching an end face, and the ratio of diaphragm excursion between anterior-posterior positions and the lung shadows of the shape of the contours were treated as not obtainable for those images.

For 4D-Lung, five criteria for exclusion from the study were fixed before the data were obtained, from the wording of tool outputs only (the tool that selects phases returns "exclude"; the transform does not match in either phase; the CT cannot be read or the grids do not match; the mask of the heart, any of the five lung lobes, or the fourth or eighth thoracic vertebra cannot be read, is empty or is on a different grid; the grids of the CT of the two phases differ).

For cases with a field-of-view flag, results with and without those cases were both reported. There are two kinds of flag: cases with a phase in which the lung touches the cranial or caudal end face of the image (for DIR-Lab COPDgene, both the result excluding five cases fixed by name in advance and the result excluding only the two cases in which the body of the lung touches); and cases in which, in the output of the check of the masks, any of the five lung lobes or the ribs touches the left or right end face in either phase.

### Independence

Table 3 shows, for each component, whether its value was obtained without the test data and whether it was chosen before the test data were seen. What is stated as an independent test concerns the 19 persons of 4D-Lung: for the craniocaudal components, both the values and the choices were decided without seeing these data. This is, however, within the range of quiet breathing, and the decision to include the thoracic width and the transverse cardiac diameter in the primary image and the selection of their values were made after values on the measured side had been seen.

### Verification of the tools

The tools were written in one session of a large language model and verified in a separate session on synthetic volumes (Supplementary Table S19). The projection tool and the tool that computes the diaphragm excursion have no self-test; the projection tool was run on synthetic volumes in the checks of the tools that call it. The version of each tool was recorded before it was run on real data (Supplementary Table S3). The run on all real cases was done after registration and after verification of the tools. As one check, it was confirmed in all cases that the quantities of the zero-displacement image were identical in all digits to the values measured directly on the inspiratory image. The measurement of the shape of the contours and the aggregation were done with Python 3.11.15, NumPy 2.4.6, SciPy 1.17.1 and NiBabel 5.4.2. The run on all cases was done in the same environment; its records do not state the versions.

### Registration and changes from the plan

The analysis plan was registered twice in OSF Registries: the original registration (https://osf.io/8eh9v, 6 December 2026) and the amended registration (https://osf.io/p3v4q, 9 December 2026). The two registrations refer to each other and were made public on 29 December 2026. The plan attached to the registrations is authoritative in Japanese; the English version is its translation.

Before the original registration, the following took place. On 4 December 2026, before any image was made, the construction of the primary image was changed: a coefficient for the width derived from the public data was removed from the primary image, and the thoracic width and the transverse cardiac diameter were set by ratios from the literature. The values and the categories were decided by the session that read the literature, from the printed values in the literature and the wording of the original reports of the datasets only. The session that wrote the plan and the principal investigator had seen the measured values and therefore did not select the values. On the same day, three secondary quantities were added (the craniocaudal position of the heart, the ratio of diaphragm excursion between anterior-posterior positions, and the shape of the contours).

The rules were amended once. Before the run on all cases, a trial on one case and a preview tool that outputs words only were run (7–8 December 2026). The numbers of cases in which the primary image was expected to remain were 6 in 4D-Lung, 4 in DIR-Lab 4DCT and 1 in DIR-Lab COPDgene. After reading the words for each case (the category of exclusion, the name of the structure touched at the end face, and the reason for stopping), the following three were changed as a single amendment. (1) Exclusion at the end face was limited to cases in which a structure that enters the measurement of the primary quantity is touched, and images in which only the lung is touched were kept with a flag. (2) The profile of the diaphragm component was changed; this changes the synthesised images of all cases. (3) The way the inverse of the craniocaudal field is solved was changed, and the condition that the field does not fold between adjacent voxels was added to the limits of the field. We saw which cases were excluded for which reason and changed only the rules corresponding to the categories of exclusion. Neither the authors nor any model session had seen the synthesised images or their primary quantities and errors. At the same time, one sensitivity analysis was added (the analysis restricted to cases without the flag for lung touching an end face).

There were two deviations from the registered plan. First, the tool that runs the synthesis was replaced, during the run on all cases (after 5 images had been completed), with a version that can run in parallel. The construction of the images, the exclusion rules, the measurements and the rule for the stretch are the same, and before the replacement it was confirmed on synthetic volumes, by a separate session, that the results were identical in all digits. Second, the registration stated that the shape of the contours would be reported as "not measured" if verification of its tool was not completed in time for the run on all cases. It was not completed in time, but after the run on all cases the tool was written, verified on synthetic volumes by a separate session, and then used. This decision and the construction of the tool were fixed before anyone opened any quantity (15 December 2026). The definition of the shape of the contours is as registered.

In the run on all cases (10–15 December 2026), the first working folder was not used; the run was restarted from the beginning in a new folder, stopped twice, and was continued with the same command.

Details not written in the registration were decided before the values were seen (15 December 2026) (Supplementary Table S5).

The summary of the diaphragm excursion and the counts of the lung mask volumes of the two phases in 4D-Lung were obtained after the run on all cases and the aggregation, with a tool that only counts.

### Analysis not in the registered plan

After seeing the result of the primary test, we added one descriptive analysis. For the same pairs as in the primary test, the difference obtained by subtracting the error of the primary image from the error of the cardiothoracic ratio of the zero-displacement image was computed for each case, and for each dataset the Hodges–Lehmann estimate (the median of all pairwise averages of the differences, each difference being paired also with itself) and a 95 % interval determined from the exact distribution of the Wilcoxon signed-rank statistic were computed. Because the numbers of pairs are small and the distribution is discrete, the achieved confidence level is at least 95 %. No value pooling the three datasets was computed. This analysis was not used for the primary test. The method and the wording for each outcome were decided before the values of this analysis were seen.

### Second analysis not in the registered plan

A second descriptive analysis was added after the first. No image is made. For each case of the pairs of the primary test, the cardiothoracic ratio of the zero-displacement image was multiplied by the ratio of the literature values (1.05/0.95 in the deep category and 1.00/(1/1.01) = 1.01 in the quiet category; not rounded), and the magnitude of its difference from the cardiothoracic ratio of the measured expiratory image was taken as the error of the direct correction. For each dataset, the median, minimum and maximum of this error were tabulated together with those of the primary image and the zero-displacement image. For each case, the error of the primary image was subtracted from the error of the direct correction (positive when the error of the primary image is smaller), and for each dataset the median, minimum and maximum, the numbers of positive, negative and zero differences, the Hodges–Lehmann estimate, and a 95 % interval from the exact distribution of the Wilcoxon signed-rank statistic with its achieved confidence level were computed, in the same way as in the first analysis. No test, no p value, no value pooling the three datasets, no figure and no other comparison were made. The method and the sentence to be written for each outcome were fixed before the values of this analysis were seen. The cardiothoracic ratios on the measured side had been seen earlier (Supplementary Table S4).

### Check of the selection of the diaphragm surface (added after registration)

After the results of the primary test and of the two added analyses had been seen, we checked how the selection of the diaphragm surface affects the left-sided inputs of the synthesis (27 December 2026). The check was not in the registered plan. It was made with a tool that only reads the masks and the recorded quantities, in the 38 cases and the 494 synthesised images that passed the exclusion checks. No image was remade, no test was applied, and the primary analysis was left as registered.

The diaphragm surface is used for the dome of each side, for the anterior and posterior positions, for the ratio of diaphragm excursion between anterior-posterior positions, and, in the synthesis, for the height above which the displacement decreases towards the lung apex and for the range over which the anterior-posterior ratio is applied. The diaphragm excursion, the displacement of the heart and the thoracic width do not use it.

Three other selections were compared with the registered one: (i) on both sides, columns with either the liver or the spleen mask within 15 mm below the lung base; (ii) on the left, columns with the spleen, stomach or liver mask; and (iii) the registered selection after gaps within the liver and spleen masks were filled (in-plane closing of 5 mm and hole filling). The numbers are given in Supplementary Table S20. With (i) and (ii), none of the right-sided quantities changed. With (i), the height of the left dome at inspiration differed from the registered one by more than 5 mm in 7 of the 38 cases, and with (ii) in 11.

The principal investigator inspected 76 sections by eye: for the inspiratory CT of each of the 38 cases, one sagittal section on the right and one on the left, through the dome of the diaphragm surface of that side (or, for a side without a surface, through the left-right midpoint of the lung of that side). The points inspected were the columns of the lung base in the section (one for each anterior-posterior position), as drawn on the image. Of the 76 sections, 38 had points at the posterior end of the lung base at which the liver or the spleen was visible but which were not part of the diaphragm surface, 36 had none, and 2 could not be judged. Among these 38 sections, the median number of such points per section was one.

### Radiograph records and the form of the components

This analysis is not a comparison of images with measurement, nor is it test data; it was not prespecified. From records of points and lines placed independently by two radiological technologists on two supine frontal chest radiographs (at maximal inspiration and at quiet expiration) of a different population (healthy volunteers), we examined the changes from inspiration to expiration and the relations between them. Before the values were seen, it was decided that the components and values of the displacement field would not be changed whatever the result. The subjects, the imaging and the measurement procedure are reported in [47].

Every quantity is, for each person, the difference expiration minus inspiration, formed from distances between points on the same radiograph. The quantities are lengths on the detector (mm); magnification was not corrected. Craniocaudal positions were taken as positive caudally. The diaphragm excursion on the radiograph is the mean craniocaudal position of the left and right domes minus the craniocaudal position of the upper end of the spinous process of the fourth thoracic vertebra. The change in the craniocaudal length of the lung is the craniocaudal position of the dome minus that of the lung apex; the change in the height of the lung apex is the mean craniocaudal position of the left and right apices minus that of the fourth thoracic vertebra; and the change in the height of the heart border is the craniocaudal position of the most lateral point of the heart border minus that of the fourth thoracic vertebra. The change in transverse cardiac diameter is the difference between the left-right positions of the most lateral points of the left and right heart borders, and the change in inner thoracic diameter is the difference between the left-right positions of the points on the inner margins of the left and right ribs taken at the level of the upper margin of the body of the eighth thoracic vertebra. For each quantity, the values of the observers for whom it could be obtained were averaged. Means of left and right were computed only in persons in whom both sides could be obtained.

Relations were expressed as the correlation coefficient and the slope of a least-squares line with intercept, with its 95 % confidence interval. Whether the lung apex could be used as the reference for height had been decided, before the values were seen, by whether the 95 % confidence interval of the mean change in the height of the lung apex included 0.

The most lateral point of the heart border is defined by its left-right position, and its craniocaudal position is poorly determined. In addition, the change in the height of the heart border and the diaphragm excursion on the radiograph are both taken from the same reference (the fourth thoracic vertebra), so that variation in the reference point enters both and acts to strengthen the relation.

### Literature search

Reports of methods that make an image of another respiratory phase were searched in PubMed on 29 November 2026 with three formulas fixed before the search, and the reports selected from the results and reports traced from their reference lists were read. The numbers of records returned were 179, 102 and 47. arXiv was searched with one fixed string in the abstract field (10 records). Searches of Google Scholar that had been planned were not done. The full text of three reports could not be obtained, and these were not read.

Formula A: ((inspiratory[tiab] OR inspiration[tiab] OR inhale[tiab] OR inhalation[tiab]) AND (expiratory[tiab] OR expiration[tiab] OR exhale[tiab] OR exhalation[tiab])) AND ("computed tomography"[tiab] OR CT[tiab] OR "Tomography, X-Ray Computed"[Mesh]) AND (synthe*[tiab] OR generat*[tiab] OR simulat*[tiab] OR predict*[tiab] OR virtual[tiab] OR "image-to-image"[tiab]) AND (deform*[tiab] OR warp*[tiab] OR "displacement field"[tiab] OR "motion model"[tiab] OR generative[tiab] OR "deep learning"[tiab] OR "neural network"[tiab] OR biomechanic*[tiab] OR "finite element"[tiab] OR "model-based"[tiab])

Formula A2: (4DCT[tiab] OR "4D-CT"[tiab] OR "4D CT"[tiab] OR "four-dimensional CT"[tiab] OR "four-dimensional computed tomography"[tiab]) AND (synthe*[tiab] OR generat*[tiab] OR simulat*[tiab] OR predict*[tiab]) AND ("single CT"[tiab] OR "static CT"[tiab] OR "3D CT"[tiab] OR "single 3D"[tiab] OR "single-phase"[tiab] OR "single phase"[tiab] OR "one phase"[tiab] OR "breath-hold CT"[tiab] OR "static 3D"[tiab] OR "static image*"[tiab]) AND (lung[tiab] OR thorax[tiab] OR thoracic[tiab] OR chest[tiab] OR respirat*[tiab])

Formula B: ("respiratory motion model*"[tiab] OR "breathing motion model*"[tiab] OR ("motion model*"[tiab] AND (respirat*[tiab] OR breathing[tiab]))) AND (lung[tiab] OR thorax[tiab] OR thoracic[tiab] OR chest[tiab] OR heart[tiab] OR cardiac[tiab]) AND (diaphragm*[tiab] OR surrogate*[tiab]) AND ("computed tomography"[tiab] OR CT[tiab] OR 4DCT[tiab] OR "4D-CT"[tiab])

## Supplementary Tables

**Supplementary Table S1.** Subjects, body position, breathing condition and imaging of the reports from which the values were taken. Only what is stated in the original reports is given. "Not stated" means that the original report has no word for body position.

| **Report** | **Component for which the value was used** | **Subjects** | **Body position (wording of the original report)** | **Breathing condition** | **Imaging** |
|---|---|---|---|---|---|
| Takazakura 2004 | Anterior-posterior ratio | 10 healthy men | Sitting and supine | Slow deep breathing between maximal inspiration and maximal expiration | Dynamic MRI |
| Traser 2017 | Anterior-posterior ratio | 6 professional singers | Supine | Vital-capacity breathing and sustained phonation | Dynamic MRI |
| Yang 2022 | Anterior-posterior ratio; thoracic width (quiet category, and the ratios at three heights of a sensitivity image) | 74 men with normal lung function | Not stated | Quiet breathing and deep breathing | Dynamic MRI during free breathing |
| Craighero 2005 | Anterior-posterior ratio | 1 healthy man | Supine | Quiet breathing and breathing of maximal amplitude | Dynamic MRI |
| McLeish 2002 | Craniocaudal displacement of the heart | 8 healthy persons and 10 patients (1 excluded) | Not stated | Several positions including normal end-expiration to end-inspiration | Breath-hold MRI |
| Wang 1995 | Craniocaudal stretch of the heart | 10 healthy persons | Not stated | Range of quiet breathing | Breath-hold MRI |
| Dey 2009 | Craniocaudal stretch of the heart (support for the direction) | 32 patients | Supine | Quiet free breathing | 4D-CT (10 phases) |
| Tomita 2015 | Thoracic width and lateral widening of the heart (deep category) | 43 patients with known or suspected chest disease | Not stated | Maximal inspiration and end of expiration, breath-hold | CT (inspiration and expiration on the same day; diameters on axial images) |

**Supplementary Table S2.** Images made, the rule for the stretch of the heart, and the sentences fixed for each outcome.

| **Name** | **Components included** | **Role** |
|---|---|---|
| S0 (zero-displacement image) | None (a field of zero displacement is passed through the same tool) | Comparator of the primary test |
| S1 | Diaphragm displacement only | Comparator of the secondary reading (an image moved by the diaphragm excursion alone, using no literature value) |
| S2 | S1 + anterior-posterior ratio | Record by component |
| S3 | S2 + craniocaudal displacement of the heart | Same as above |
| S4 | S3 + craniocaudal stretch of the heart (0.30) | Same as above |
| M (primary image) | Diaphragm displacement, anterior-posterior ratio, craniocaudal displacement of the heart, thoracic width and lateral widening of the heart (and the stretch of the heart by the rule below) | Primary test |
| Sensitivity for the anterior-posterior ratio and the ratio for the displacement of the heart | Images in which the anterior-posterior ratio of M is replaced by 1.60 and 2.52, and the ratio for the displacement of the heart by 0.28 and 0.56, one at a time (four images) | Sensitivity |
| Sensitivity 1 | The ratio of the transverse cardiac diameter of M set to 1.00 (deep category only; in the quiet category it is the same image as M and is not made) | Sensitivity |
| Sensitivity 2 | The ratios of the thoracic width and of the transverse cardiac diameter of M | Sensitivity |
| **Name** | **Components included** | **Role** |
|  | set to the deep-category values in all datasets |  |
| Sensitivity 3 | The thoracic-width ratio of DIR-Lab COPDgene set to height-dependent values: 1/1.07 at the aortic arch, 1/1.04 at the tracheal bifurcation, 1/1.04 at the dome of the liver (deep breathing in Yang 2022). The heights are those of the most cranial voxel of the inspiratory aorta mask, the most caudal voxel of the trachea mask, and the most cranial voxel of the liver mask. Linear in between, end values outside. The ratio applied to the heart is read at the height in the inspiratory image, and the thoracic-width ratio is read at the height after craniocaudal displacement (therefore, where the craniocaudally displaced heart enters the region between the arch and the bifurcation, the resulting ratio of the transverse cardiac diameter may deviate from the set ratio). Cases in which the image cannot be made are not made, and their number is reported | Sensitivity |
| Mk | The thoracic width of M replaced by the coefficient derived from DIR-Lab COPDgene (width ratio = 1 − 0.171 × diaphragm excursion ÷ inspiratory inner thoracic diameter) | Sensitivity. An image that is not independent |
| Adding the group mean only | No image is made. To the quantity measured on the inspiratory image of the case, the mean of the measured change of the other cases of the same dataset, excluding that case, is added | Comparator |
| **Result** | **Sentence to be written** |  |
| The test shows a difference and the median error is smaller for the primary image | "In this dataset, the cardiothoracic ratio of the synthesised image was closer to the measured expiration than when the inspiratory image was used unmodified" |  |
| A difference could not be shown | "In this dataset, it could not be shown that the cardiothoracic ratio of the synthesised image is closer to measurement than when the inspiratory image is used unmodified" |  |
| The test shows a difference and the median error is larger for the primary image | "In this dataset, the cardiothoracic ratio of the synthesised image was farther from measurement than when the inspiratory image was used unmodified". No reason is conjectured. The table of errors of the images with |  |
| **Result** | **Sentence to be written** |  |
|  | components added one at a time is shown alongside |  |
| In every case | The median and range of the error, and the number of cases in which the primary image was closer, are given in a table for each dataset. If the results of the three datasets differ, they are written as they differ. Components, values, quantities and tests are not changed after the results are seen |  |
| **95 % interval of the difference** | **Sentence** |  |
| Includes 0 | From these data it cannot be said that making the image brings the cardiothoracic ratio either closer to or farther from measurement than multiplying by the ratios directly. |  |
| Entirely above 0 | In this dataset, the error of the primary image was smaller than when the ratios were multiplied directly. |  |
| Entirely below 0 | In this dataset, the error when the ratios were multiplied directly was smaller than that of the primary image. |  |

Rule for whether the stretch of the heart is included in the primary image: the primary image is made with the stretch ratio at both 0 and 0.30, and for each case the absolute difference between the two cardiothoracic ratios is computed. If the median over all cases of the three datasets combined is less than 0.5 percentage points, the primary image has the stretch ratio 0; if it is 0.5 percentage points or more, it has 0.30. Only comparisons between synthesised images are used; measured data are not seen.
Sentences to be written for each outcome of the primary test (registered wording):
The full registered wording is given in the registrations [45, 46].
Sentences for the second analysis not in the registered plan (fixed before its values were seen):

**Supplementary Table S3.** Tools.

| **Role** | **File** | **When the version was recorded** |
|---|---|---|
| Warping | field_warp_v03.py | In the registration |
| Diaphragm excursion and measurements on the measured side | copd_rib.py | In the registration |
| Called by the tool above | fov_circle.py | After registration |
| Frontal projection, cardiothoracic ratio and quantities on the projection | make_drr_v2.py | In the registration |
| Craniocaudal position of the heart; ratio of diaphragm excursion between anterior-posterior positions | measure_q56_v01.py | In the registration |
| Craniocaudal field | make_vertical_field_v02.py | In the registration |
| End-face check | edge_face_v02.py | In the registration |
| Field component | make_cavity_field_v01.py | After registration, before the run on real data |
| Field component | make_lateral_compose_v02.py | Same as above |
| Field component | paste_cavity_v02.py | Same as above |
| Run of the synthesis (diaphragm excursion, measurements on the measured side, and the first 5 images) | run_synth_v03.py | In the registration |
| Run of the synthesis (all later images; parallel version) | run_synth_v05.py | 10 December 2026, before the replacement |
| Shape of the contours | measure_q7_v01.py | 15 December 2026, before use on real data |
| Aggregation and tests | shuukei_v02.py | Same as above |
| List of field-of-view flags (tool) | make_fov_v01.py | 15 December 2026, before aggregation |
| List of field-of-view flags (data file) | fov_list.csv | Same as above |
| Preview (words only) | precheck_v02.py | In the registration |
| Summary of the diaphragm excursion and | matome_d_v01.py | 18 December 2026, after the run on all cases |
| **Role** | **File** | **When the version was recorded** |
| counts of lung mask volumes (counting only) |  | and the aggregation |
| Analysis not in the registered plan (per-case difference in error) and its figures | sa_no_kukan_v03.py | 18 December 2026, after the result of the primary test |
| Second analysis not in the registered plan (direct multiplication by the literature ratios) | chokusetsu_v01.py | 18 December 2026, after the results of the primary test and of the first added analysis |
| Re-ordering of the measured side | arrange_measured_v01.py | 5 December 2026, before the original registration |
| Check of the masks (whether each label could be read, was not empty, was on the same grid as the CT, and touched an end face) | mask_check_v02.py | 24 November 2026 (run on 25 November 2026) |
| Check of the labels (first and second checks) | label_terasu_v02.py | 19 December 2026, before use on real data |
| Images of the flagged cases, made for inspection by eye | label_miru_v01.py | Same as above |
| Drawing of Figures 1 and 2 | zu12_v05.py | 24 December 2026, before the figures were drawn |
| Check of the selection of the diaphragm surface (a tool that only reads) | men_retsu_v04.py | 27 December 2026, before use on real data |
| Sections for inspection by eye in the check of the selection of the diaphragm surface | men_danmen_v02.py | 27 December 2026, before use on real data |

Environment: python 3.11.15, numpy 2.4.6, scipy 1.17.1, nibabel 5.4.2.
Note: The values of the analysis not in the registered plan were obtained with the second version of the tool; the third version redrew the figures to the journal's specifications and reproduced the summary table digit for digit.

**Supplementary Table S4.** What was decided when, and what had been seen by then.

| **Time** | **What was done** | **What had been seen by then, and by whom** |
|---|---|---|
| From 21 September 2026 (with earlier versions of the tools). The values used in the primary test were measured on 10 December 2026 | Values on the measured side (cardiothoracic ratio, transverse cardiac diameter, thoracic width, heart borders) were measured in the public data | — |
| 29 November to 4 December 2026 | Collection and reading of the literature | Done after the values measured in the public data had been obtained. The session that selected the literature values had also seen the mean change in transverse cardiac diameter of the breath-hold data, the width coefficient, and the range of the diaphragm excursion |
| 4 December 2026 | The construction of the primary image was changed. The width coefficient derived from the public data was removed from the primary image, and the thoracic width and the transverse cardiac diameter were set to literature ratios. The values and the categories were decided by the session that had read the literature, only from the values printed in the literature and the wording of the original reports of the data. Three secondary quantities were added | No synthesised image had been made. The session that wrote the plan and the principal investigator had seen the measured values and therefore did not select the values |
| 6 December 2026 | Original registration (decision rule, | Neither the authors nor any model |
| **Time** | **What was done** | **What had been seen by then, and by whom** |
|  | primary quantity, exclusion criteria, rule for whether the stretch is included) | session had seen the comparison between synthesised images and measurement. Values on the measured side had already been seen by the session that wrote the tools, the session that wrote the plan and the principal investigator |
| 7–8 December 2026 | A trial on one case (one of the 10 cases of DIR-Lab COPDgene) and a preview tool that outputs words only | The words for each case were read (the exclusion category, the names of the structures that touched an end face, the reason for stopping). Neither the authors nor any model session saw the synthesised images, the primary quantity and its error, or values written by the tools such as the diaphragm excursion |
| 9 December 2026 | Amended registration. The exclusion criteria, the form of the field of the primary image and the solving procedure were changed as one amendment. One sensitivity analysis was added | Which cases were excluded for which reason was seen, and only the rules corresponding to the exclusion categories were changed. Neither the authors nor any model session had seen the comparison between synthesised images and measurement |
| 10 to 15 December 2026 (stopped by an automatic restart of the computer on 13 December and resumed the same day) | Run on all cases (38 cases, 514 images) | Until the run on all cases, neither the authors nor any model session saw the quantities or looked at the images |
| During the run on all cases | Whether the stretch enters the primary image was decided by the tool with the registered rule | Decided by comparison between synthesised images; measurement was not used |
| 15 December 2026 | The tool that measures the shape of the contours was written and verified after the run on all cases. Six decisions on points not written in the registration were recorded | Before the quantities were opened |
| 17 December 2026 (the shape of the contours was measured on 16 and 17 December) | Aggregation and the primary test (once per dataset, three times in total) | — |
| 18 December 2026 | The summary of the diaphragm excursion and the counts of lung volumes were produced (a tool that only counts) | After the result of the primary test was known. Not used for the test |
| 18 December 2026 | One descriptive analysis not in the registered plan was added (estimate and interval of the per-case difference in error) | After the result of the primary test had been seen. The method and the wording for each outcome were decided before the values of this analysis were seen |
| 18 December 2026 | A second descriptive analysis not in the registered plan was added (the inspiratory cardiothoracic ratio multiplied directly by the literature ratios, compared with the primary image) | After the results of the primary test and of the first added analysis had been seen. The method and the wording for each outcome were fixed before the values of this analysis were seen (23:04); the tool was run at 23:17. The cardiothoracic ratios on the measured side had been seen earlier |
| 19 December 2026 | The labels of the eighth thoracic vertebra and of the ribs were checked with a tool, and the flagged images were inspected by eye (not in the registered plan) | After the results of the primary test and of the two added analyses had been seen. The method, the thresholds and the handling were fixed before the values of this check were seen; the answers for the |
| **Time** | **What was done** | **What had been seen by then, and by whom** |
|  |  | inspection were fixed before the images were seen |
| 27 December 2026 | The selection of the diaphragm surface was checked with a tool that only reads, and sections were inspected by eye (not in the registered plan) | After the results of the primary test and of the two added analyses had been seen. No image was remade and no test was applied |

**Supplementary Table S5.** Decisions on points not written in the registration (made before the values were seen, 15 December 2026)

| **#** | **Decision** |
|---|---|
| 1 | The test uses the default of the library used (SciPy). Pairs with a difference of 0 are dropped |
| 2 | If the test shows a difference and the median errors are equal, it is written that the case "does not fall under the rules of the table" |
| 3 | "Adding the group mean only" is produced for the cardiothoracic ratio only |
| 4 | Ten details of the shape of the contours: (1) the geometry is that of the projection tool, set for each image from its own CT; (2) the heart shadow is the projection of the same heart mask as for the transverse cardiac diameter; (3) the right and left lungs are projected separately; (4) the reference point is the projection of the centroid of the mask of the eighth thoracic vertebra; (5) the shadow of the synthesised image is translated by whole pixels (rounded half up), without interpolation or rotation, and pixels moved outside the detector are discarded; (6) the Dice coefficient is 2\|A∩B\|/(\|A\|+\|B\|), counted in pixels; (7) a contour pixel is a shadow pixel with at least one of its four neighbours outside the shadow, and the distances from each contour pixel to the nearest pixel of the other contour (Euclidean, 0.4 mm per pixel) are pooled over both directions for the mean and the 95th percentile; (8) the lung shadows are not obtainable for an image with the flag for lung touching an end face, no shadow is obtainable when the vertebra mask is missing, and an empty shadow is not obtainable; (9) the images are the primary image, the image with the diaphragm displacement alone and the zero-displacement image that passed, each compared with the measured expiratory image of the same case; (10) the Dice coefficient is given to six decimal places and distances to four (mm). |
| 5 | The shape of the contours is measured for the images named in Section 5 of the registration: the primary image, the image with the diaphragm displacement alone, and the zero-displacement image (a row of Section 7 can be read as including other images; the definition in Section 5 was followed) |
| 6 | In a dataset in which 5 or fewer pairs remain after excluding cases with a field-of-view flag, no test is done |

**Supplementary Table S6.** Numbers of the replacement construction, and how the sensitivity image is read.

| **Number** | **What it is** | **How it was decided** |
|---|---|---|
| 20 mm | Width over which the field is joined laterally from the columns containing the heart (the columns below it) | Not a literature value. Decided only from synthetic volumes and formulas (neither measured data nor quantities of synthesised images were seen) |
| 30 mm | Distance over which the lateral widening of the heart returns to 0 from the heart mask | Same as above |
| 0.2 and 1.8 | Limits on the craniocaudal stretch factor of the field | Same as above |
| Steps of 5 mm | Step in which the width for joining the field above the heart is searched. The width is the smallest value for which the stretch factor is within the limits, and differs between images | Same as above |
| Four slice thicknesses | Width over which the organs are matched craniocaudally when the extent of the thoracic cavity is made (wording of the registration) | Same as above |
| Reading of the sensitivity image with ratios at three heights | The ratio applied to the heart is read at the height in the inspiratory image, and the thoracic-width ratio at the height after craniocaudal displacement. Where the craniocaudally displaced heart enters the region between the aortic arch and the tracheal bifurcation, the resulting ratio of the transverse cardiac diameter may deviate from the set ratio (sensitivity image only) | — |

**Supplementary Table S7.**
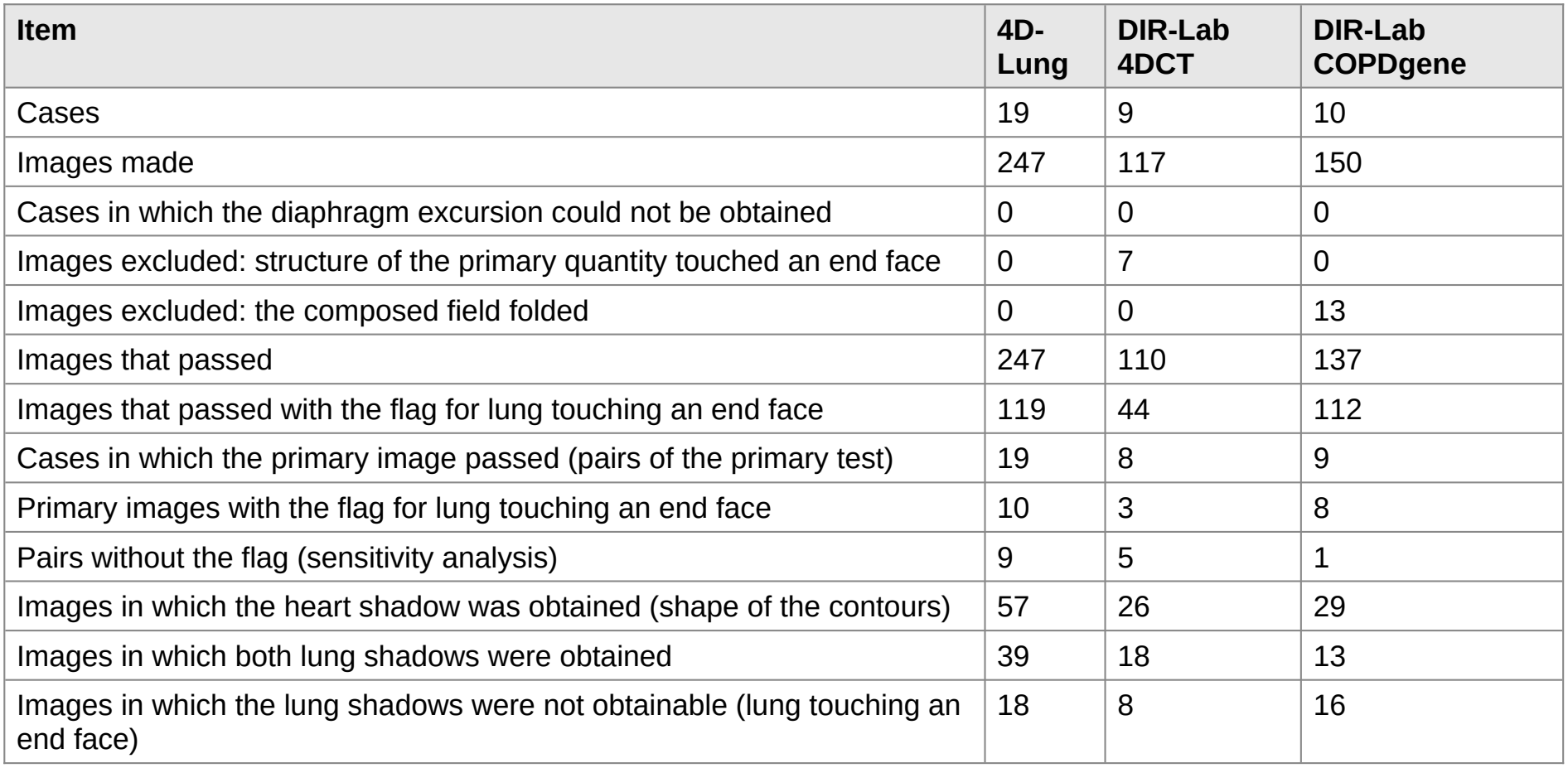
Numbers of cases and images.

| **Item** | **4D-Lung** | **DIR-Lab 4DCT** | **DIR-Lab COPDgene** |
|---|---|---|---|
| Cases | 19 | 9 | 10 |
| Images made | 247 | 117 | 150 |
| Cases in which the diaphragm excursion could not be obtained | 0 | 0 | 0 |
| Images excluded: structure of the primary quantity touched an end face | 0 | 7 | 0 |
| Images excluded: the composed field folded | 0 | 0 | 13 |
| Images that passed | 247 | 110 | 137 |
| Images that passed with the flag for lung touching an end face | 119 | 44 | 112 |
| Cases in which the primary image passed (pairs of the primary test) | 19 | 8 | 9 |
| Primary images with the flag for lung touching an end face | 10 | 3 | 8 |
| Pairs without the flag (sensitivity analysis) | 9 | 5 | 1 |
| Images in which the heart shadow was obtained (shape of the contours) | 57 | 26 | 29 |
| Images in which both lung shadows were obtained | 39 | 18 | 13 |
| Images in which the lung shadows were not obtainable (lung touching an end face) | 18 | 8 | 16 |

**Supplementary Table S8.** Images excluded, by case.

| **Dataset** | **Case** | **Reason** | **Images excluded** | **Of which the primary image** |
|---|---|---|---|---|
| DIR-Lab 4DCT | case4 | A structure that enters the primary quantity touched an end face | 7 | 1 |
| DIR-Lab COPDgene | copd10 | The composed field folded | 3 | 0 |
| DIR-Lab COPDgene | copd4 | The composed field folded | 10 | 1 |

**Supplementary Table S9.** Per-case difference in the error of the cardiothoracic ratio (zero-displacement image minus primary image; post hoc)

| **Dataset** | **Pairs** | **Median difference** | **Minimum** | **Maximum** | **Positive / negative / zero** | **Hodges–Lehmann estimate** | **95 % interval** | **Achieved confidence level** |
|---|---|---|---|---|---|---|---|---|
| 4D-Lung | 19 | 0.0235 | −1.3768 | 1.2379 | 10 / 9 / 0 | −0.0538 | −0.4316 to 0.3259 | 0.9506 |
| DIR-Lab 4DCT | 8 | −0.1563 | −0.9055 | 1.3643 | 3 / 5 / 0 | −0.0854 | −0.5672 to 0.6404 | 0.9609 |
| DIR-Lab COPDgene | 9 | 4.5458 | −3.7769 | 5.5645 | 6 / 3 / 0 | 1.6668 | −1.9497 to 5.2168 | 0.9609 |

**Supplementary Table S10.** Primary image and adding the group mean only (cardiothoracic ratio; no test) Percentage points.

| **Dataset** | **Pairs** | **Primary image: median error (min to max)** | **Adding the group mean only: median error (min to max)** | **Cases with smaller error for the primary image** | **Cases with smaller error for adding the group mean only** | **Ties** |
|---|---|---|---|---|---|---|
| 4D-Lung | 19 | 0.7047 (0.0591 to 2.2937) | 0.9289 (0.0820 to 2.7592) | 10 | 9 | 0 |
| DIR-Lab 4DCT | 8 | 1.1430 (0.2985 to 2.4624) | 1.6012 (0.3501 to 2.8167) | 6 | 2 | 0 |
| DIR-Lab COPDgene | 9 | 4.0965 (0.7436 to 8.8999) | 4.2775 (0.1500 to 8.0806) | 4 | 5 | 0 |

**Supplementary Table S11.** Error of the cardiothoracic ratio for images with components added one at a time (no test) Percentage points.

| **Image** | **4D-Lung: n; median error (min to max)** | **DIR-Lab 4DCT: n; median error (min to max)** | **DIR-Lab COPDgene: n; median error (min to max)** |
|---|---|---|---|
| Zero displacement (S0) | 19; 0.8636 (0.0612 to 2.6304) | 9; 1.0001 (0.1682 to 3.3622) | 10; 6.0099 (1.2584 to 13.4457) |
| Diaphragm displacement alone (S1) | 19; 0.8370 (0.0596 to 3.6355) | 9; 1.3512 (0.0326 to 2.8407) | 10; 5.7109 (1.0283 to 13.0631) |
| S1 + anterior-posterior ratio (S2) | 19; 0.8636 (0.0672 to 3.6355) | 9; 1.3380 (0.0223 to 2.8407) | 10; 5.9806 (1.1684 to 13.6320) |
| S2 + craniocaudal displacement of the heart (S3) | 19; 0.9742 (0.1136 to 2.3662) | 9; 1.4224 (0.0223 to 2.8407) | 10; 5.8255 (1.2566 to 13.4986) |
| S3 + craniocaudal stretch of the heart, 0.30 (S4) | 19; 0.9277 (0.1136 to 2.3669) | 9; 1.3240 (0.0223 to 2.8407) | 10; 5.8244 (1.2566 to 13.4966) |
| Primary image (M; without the stretch) | 19; 0.7047 (0.0591 to 2.2937) | 8; 1.1430 (0.2985 to 2.4624) | 9; 4.0965 (0.7436 to 8.8999) |
| M with the stretch (0.30) | 19; 0.7047 (0.0591 to 2.2937) | 8; 1.0822 (0.4200 to 2.4624) | 8; 3.9336 (0.7436 to 8.8995) |

**Supplementary Table S12.** Errors of the secondary quantities (no test)

| **Quantity** | **Image** | **4D-Lung: n; median error (min to max)** | **DIR-Lab 4DCT: n; median error (min to max)** | **DIR-Lab COPDgene: n; median error (min to max)** |
|---|---|---|---|---|
| Transverse cardiac diameter (mm) | Zero displacement (S0) | 19; 2.0000 (0.4000 to 7.2000) | 9; 3.2000 (0.8000 to 6.4000) | 10; 10.2000 (1.2000 to 31.6000) |
| Transverse cardiac diameter (mm) | Diaphragm displacement alone (S1) | 19; 2.0000 (0.4000 to 10.0000) | 9; 3.2000 (0.8000 to 6.4000) | 10; 10.2000 (0.8000 to 31.6000) |
| Transverse cardiac diameter (mm) | Primary image (M; without the stretch) | 19; 2.8000 (0.4000 to 7.2000) | 8; 2.4000 (0.8000 to 6.4000) | 9; 7.6000 (0.8000 to 24.8000) |
| Inner thoracic diameter (mm) | Zero displacement (S0) | 19; 2.0908 (0.0036 to 16.8582) | 9; 1.8537 (0.4502 to 23.6283) | 10; 8.8959 (0.4814 to 21.5359) |
| Inner thoracic diameter (mm) | Diaphragm displacement alone (S1) | 19; 1.7219 (0.1001 to 13.3650) | 9; 1.8914 (0.1055 to 17.2856) | 10; 6.8499 (0.4629 to 18.9403) |
| Inner thoracic diameter (mm) | Primary image (M; without the stretch) | 19; 1.7025 (0.0883 to 10.5515) | 8; 2.4833 (0.1873 to 14.4277) | 9; 10.5427 (1.7573 to 16.6875) |
| Left-right position of the right heart border (mm) | Zero displacement (S0) | 19; 3.4000 (0.4000 to 7.6000) | 9; 1.6000 (0.6000 to 6.4000) | 10; 8.7000 (0.4000 to 21.0000) |
| Left-right position of the right heart border (mm) | Diaphragm displacement alone (S1) | 19; 2.9000 (0.3000 to 6.6000) | 9; 1.6000 (0.0000 to 6.8000) | 10; 7.7000 (0.6000 to 19.7000) |
| Left-right position of the right heart border (mm) | Primary image (M; without the stretch) | 19; 3.6000 (0.1000 to 7.6000) | 8; 0.8000 (0.0000 to 3.7000) | 9; 6.5000 (4.0000 to 15.4000) |
| Left-right position of the left heart border (mm) | Zero displacement (S0) | 19; 2.0000 (0.0000 to 9.2000) | 9; 1.7000 (0.1000 to 6.8000) | 10; 8.2000 (5.0000 to 15.9000) |
| Left-right position of the left heart border (mm) | Diaphragm displacement alone (S1) | 19; 2.0000 (0.4000 to 6.4000) | 9; 2.1000 (0.4000 to 7.8000) | 10; 8.7000 (5.3000 to 15.3000) |
| Left-right position of the left heart border (mm) | Primary image (M; without the stretch) | 19; 1.5000 (0.4000 to 5.8000) | 8; 2.1500 (0.8000 to 6.3000) | 9; 6.4000 (4.6000 to 14.9000) |
| Craniocaudal position of the heart (mm) | Zero displacement (S0) | 19; 4.8050 (0.1633 to 11.3315) | 9; 4.0535 (1.1116 to 10.4570) | 10; 13.0627 (6.4320 to 26.4499) |
| Craniocaudal position of the heart (mm) | Diaphragm displacement alone (S1) | 19; 3.1633 (0.1935 to 7.1308) | 9; 4.7111 (1.3395 to 6.6439) | 10; 11.7788 (0.9215 to 14.9499) |
| Craniocaudal position of the heart (mm) | Primary image (M; without the stretch) | 19; 1.8824 (0.1491 to 6.9812) | 8; 2.2208 (0.3236 to 5.9549) | 9; 4.3196 (0.1426 to 8.5843) |
| Ratio of diaphragm excursion between anterior-posterior positions | Zero displacement (S0) | 0; — | 0; — | 0; — |
| Ratio of diaphragm excursion between anterior-posterior positions | Diaphragm displacement alone (S1) | 9; 0.7155 (0.1199 to 4.6693) | 3; 2.0947 (0.7914 to 2.8709) | 2; 0.5826 (0.1071 to 1.0581) |
| Ratio of diaphragm excursion between anterior-posterior positions | Primary image (M; without the stretch) | 6; 0.6482 (0.4583 to 1.1273) | 4; 0.7050 (0.2973 to 1.7571) | 1; 1.6542 (1.6542 to 1.6542) |

**Supplementary Table S13.** Shape of the contours.

| (a) Heart shadow |  |  |  |  |  |  |
| **Dataset** | **Image** | **n** | **Dice coefficient: median (min to max)** | **Mean distance between contours (mm)** | **95th percentile of the distance (mm)** |  |
|---|---|---|---|---|---|---|
| 4D-Lung | Primary image (M) | 19 | 0.9358 (0.8519 to 0.9679) | 3.5245 (1.6427 to 6.5794) | 6.8469 (2.8284 to 13.6000) |  |
| 4D-Lung | Diaphragm displacement alone (S1) | 19 | 0.9318 (0.8158 to 0.9662) | 3.4420 (1.7972 to 6.6010) | 7.3190 (3.1241 to 11.2000) |  |
| DIR-Lab 4DCT | Primary image (M) | 8 | 0.9396 (0.8889 to 0.9768) | 3.2271 (1.2544 to 5.9243) | 6.8553 (3.4176 to 13.2027) |  |
| DIR-Lab 4DCT | Diaphragm displacement alone (S1) | 9 | 0.9244 (0.8970 to 0.9532) | 4.0807 (2.1122 to 6.0327) | 8.0000 (5.0912 to 16.1381) |  |
| DIR-Lab COPDgene | Primary image (M) | 9 | 0.8684 (0.7445 to 0.9445) | 6.9380 (3.0562 to 10.4193) | 14.8000 (8.4758 to 21.3394) |  |
| DIR-Lab COPDgene | Diaphragm displacement alone (S1) | 10 | 0.7370 (0.6582 to 0.8988) | 12.0692 (5.4052 to 15.3013) | 22.3279 (12.0000 to 32.3727) |  |
| (b) Lung shadows |  |  |  |  |  |  |
| The quantities for the lung shadows include the consequence of entering the measured diaphragm excursion and are therefore not read as a result. |  |  |  |  |  |  |
| **Dataset** | **Shadow** | **Image** | **n** | **Dice coefficient: median (min to max)** | **Mean distance between contours (mm)** | **95th percentile of the distance (mm)** |
| 4D-Lung | Right lung | Primary image (M) | 9 | 0.9664 (0.9473 to 0.9852) | 4.0055 (2.4708 to 5.1691) | 10.5981 (4.0000 to 15.6113) |
| **Dataset** | **Shadow** | **Image** | **n** | **Dice coefficient: median (min to max)** | **Mean distance between contours (mm)** | **95th percentile of the distance (mm)** |
| 4D-Lung | Right lung | Diaphragm displacement alone (S1) | 11 | 0.9611 (0.9331 to 0.9909) | 4.2550 (2.1049 to 5.8991) | 11.7644 (3.2000 to 37.2285) |
| 4D-Lung | Right lung | Zero displacement (S0) | 19 | 0.9520 (0.9376 to 0.9909) | 3.9876 (2.3621 to 7.8424) | 14.8051 (3.2000 to 34.3780) |
| 4D-Lung | Left lung | Primary image (M) | 9 | 0.9687 (0.9638 to 0.9889) | 2.3796 (1.0313 to 3.3755) | 6.6573 (2.6833 to 14.1718) |
| 4D-Lung | Left lung | Diaphragm displacement alone (S1) | 11 | 0.9646 (0.9517 to 0.9931) | 2.7296 (0.7412 to 3.9569) | 8.8091 (2.8028 to 13.2000) |
| 4D-Lung | Left lung | Zero displacement (S0) | 19 | 0.9609 (0.9258 to 0.9933) | 3.2098 (0.7193 to 6.0962) | 14.8014 (3.2249 to 25.5825) |
| DIR-Lab 4DCT | Right lung | Primary image (M) | 5 | 0.9638 (0.9363 to 0.9797) | 2.9163 (1.4959 to 6.3792) | 8.4380 (4.8166 to 13.6821) |
| DIR-Lab 4DCT | Right lung | Diaphragm displacement alone (S1) | 4 | 0.9560 (0.9261 to 0.9730) | 3.9970 (2.0216 to 7.4559) | 11.4902 (7.6420 to 15.9248) |
| DIR-Lab 4DCT | Right lung | Zero displacement (S0) | 9 | 0.9430 (0.8994 to 0.9838) | 5.3727 (1.2142 to 9.6970) | 20.8000 (4.9477 to 32.5011) |
| DIR-Lab 4DCT | Left lung | Primary image (M) | 5 | 0.9735 (0.9406 to 0.9804) | 2.4550 (1.3020 to 5.4349) | 8.9889 (4.5607 to 12.0333) |
| DIR-Lab 4DCT | Left lung | Diaphragm displacement alone (S1) | 4 | 0.9660 (0.9307 to 0.9828) | 2.8000 (1.1568 to 6.3384) | 8.9421 (4.9477 to 16.1245) |
| DIR-Lab 4DCT | Left lung | Zero displacement (S0) | 9 | 0.9537 (0.9071 to 0.9685) | 3.7824 (2.0651 to 9.6594) | 18.4000 (10.4690 to 39.9400) |
| DIR-Lab COPDgene | Right lung | Primary image (M) | 1 | 0.9538 (0.9538 to 0.9538) | 3.4147 (3.4147 to 3.4147) | 10.5920 (10.5920 to 10.5920) |
| DIR-Lab COPDgene | Right lung | Diaphragm displacement alone (S1) | 2 | 0.9418 (0.9369 to 0.9467) | 5.0708 (4.7378 to 5.4037) | 15.4160 (10.5279 to 20.3041) |
| DIR-Lab COPDgene | Right lung | Zero displacement (S0) | 10 | 0.8506 (0.7518 to 0.9562) | 13.6658 (4.4799 to 20.7323) | 40.2473 (10.8000 to 61.5906) |
| DIR-Lab COPDgene | Left lung | Primary image (M) | 1 | 0.9349 (0.9349 to 0.9349) | 4.3058 (4.3058 to 4.3058) | 10.2528 (10.2528 to 10.2528) |
| DIR-Lab COPDgene | Left lung | Diaphragm displacement alone (S1) | 2 | 0.9490 (0.9329 to 0.9652) | 4.0056 (3.4971 to 4.5141) | 10.8031 (8.8000 to 12.8062) |
| DIR-Lab COPDgene | Left lung | Zero displacement (S0) | 10 | 0.8716 (0.7872 to 0.9385) | 11.0899 (5.0122 to 18.0436) | 29.7054 (12.8000 to 58.4876) |

**Supplementary Table S14.** Analysis restricted to cases without the flag for lung touching an end face.

| **Dataset** | **Pairs** | **Primary image: median error (min to max)** | **Zero-displacement image: median error (min to max)** | **Cases with smaller error for the primary image** | **Cases with smaller error for the zero-displacement image** | **Ties** | **p** | **Outcome** |
|---|---|---|---|---|---|---|---|---|
| 4D-Lung | 9 | 0.5561 (0.0591 to 1.6445) | 0.7873 (0.1386 to 1.0094) | 6 | 3 | 0 | 0.910 | Could not be shown |
| DIR-Lab 4DCT | 5 | 1.4124 (0.2985 to 2.4624) | 1.0001 (0.2149 to 2.8407) | 2 | 3 | 0 | — | Not tested (5 pairs or fewer) |
| DIR-Lab COPDgene | 1 | 0.7436 (0.7436 to 0.7436) | 6.3081 (6.3081 to 6.3081) | 1 | 0 | 0 | — | Not tested (5 pairs or fewer) |
| Cases in the datasets with five pairs or fewer: |  |  |  |  |  |  |  |  |
| **Dataset** | **Case** | **Error of the primary image** | **Error of the zero-displacement image** |  |  |  |  |  |
| DIR-Lab 4DCT | case1 | 0.2985 | 0.2149 |  |  |  |  |  |
| DIR-Lab 4DCT | case10 | 0.8737 | 1.1697 |  |  |  |  |  |
| DIR-Lab 4DCT | case2 | 1.4124 | 0.9615 |  |  |  |  |  |
| DIR-Lab 4DCT | case6 | 1.9056 | 1.0001 |  |  |  |  |  |
| DIR-Lab 4DCT | case7 | 2.4624 | 2.8407 |  |  |  |  |  |
| DIR-Lab COPDgene | copd2 | 0.7436 | 6.3081 |  |  |  |  |  |

**Supplementary Table S15.**
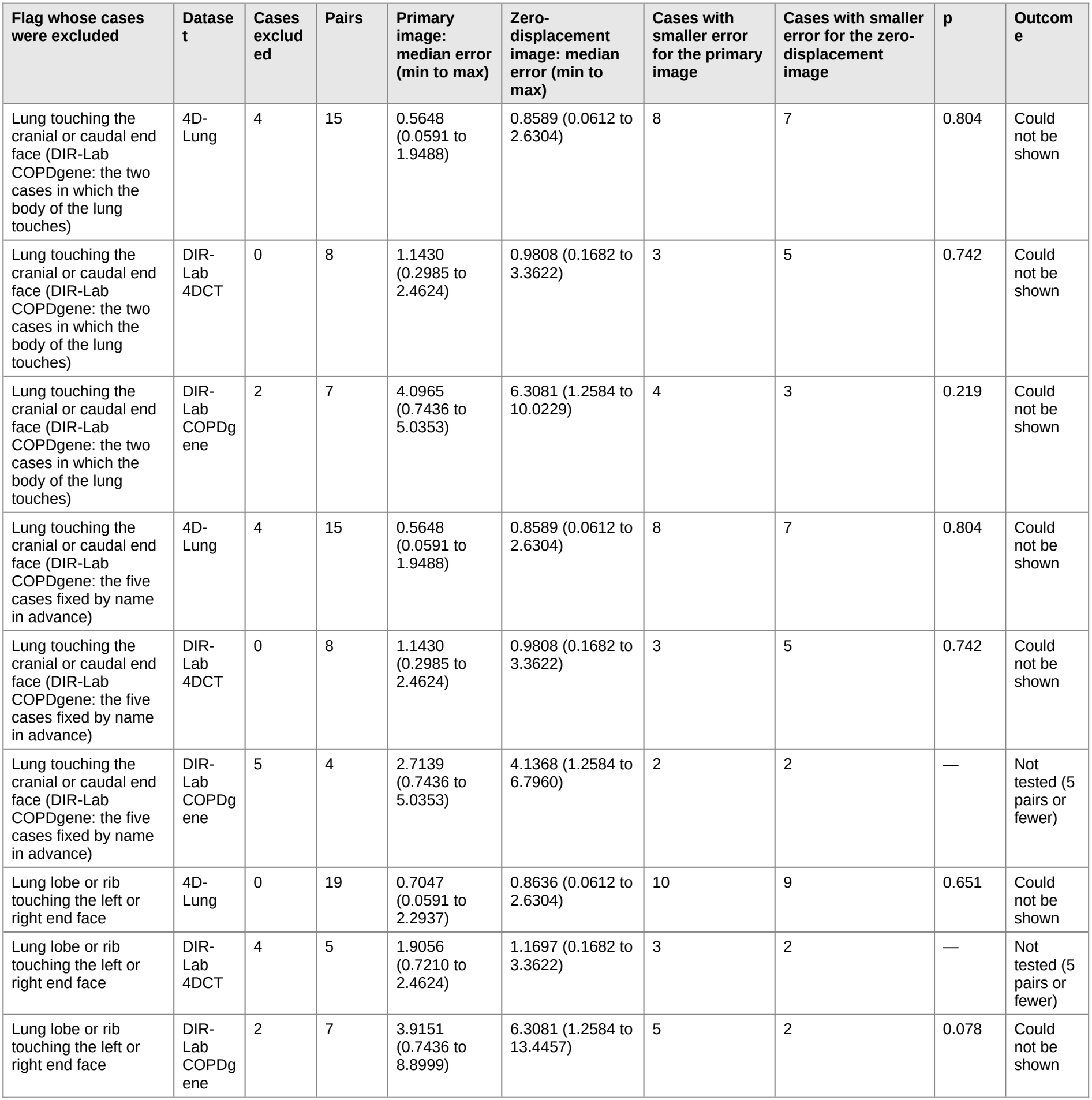
Analyses excluding cases with field-of-view flags. Percentage points.

**Supplementary Table S16.** Error of the cardiothoracic ratio for the sensitivity images (no test) Percentage points.

| **Image** | **4D-Lung: n; median error (min to max)** | **DIR-Lab 4DCT: n; median error (min to max)** | **DIR-Lab COPDgene: n; median error (min to max)** |
|---|---|---|---|
| Primary image with the stretch (0.30) | 19; 0.7047 (0.0591 to 2.2937) | 8; 1.0822 (0.4200 to 2.4624) | 8; 3.9336 (0.7436 to 8.8995) |
| Anterior-posterior ratio 1.60 | 19; 0.7047 (0.0591 to 2.2937) | 8; 1.1211 (0.4605 to 2.4624) | 9; 4.0444 (0.7461 to 8.8396) |
| Anterior-posterior ratio 2.52 | 19; 0.7047 (0.0270 to 2.2944) | 8; 1.1160 (0.2985 to 2.4624) | 8; 3.9435 (0.7436 to 8.6894) |
| Ratio for the displacement of the heart 0.28 | 19; 0.7047 (0.0292 to 2.2937) | 8; 0.8370 (0.0925 to 2.4703) | 9; 4.0965 (0.7436 to 8.7463) |
| Ratio for the displacement of the heart 0.56 | 19; 0.6292 (0.0591 to 2.2937) | 8; 1.1211 (0.4605 to 2.4624) | 8; 4.0677 (0.7436 to 8.7413) |
| Transverse cardiac diameter ratio 1.00 (deep category only) | not made | not made | 9; 3.2360 (0.8957 to 11.2627) |
| Deep-category values applied to all datasets | 19; 5.5036 (2.7149 to 7.4342) | 8; 5.5599 (2.9244 to 8.0008) | 9; 4.0965 (0.7436 to 8.8999) |
| Height-dependent thoracic width (DIR-Lab COPDgene only) | not made | not made | 9; 3.3737 (0.2309 to 9.4575) |
| Thoracic width from a coefficient derived from DIR-Lab COPDgene (not independent) | 19; 0.7555 (0.1116 to 2.2937) | 9; 1.2901 (0.4200 to 2.8407) | 9; 2.8681 (0.2182 to 10.5456) |

**Supplementary Table S17.** Definitions of the quantities of the radiograph records. All quantities are differences, expiration minus inspiration, of lengths on the detector (mm); craniocaudal positions are positive caudally.

| **Quantity** | **Definition** |
|---|---|
| Diaphragm excursion on the radiograph | Mean craniocaudal position of the left and right domes minus the craniocaudal position of the upper end of the spinous process of the fourth thoracic vertebra |
| Change in the craniocaudal length of the lung | Craniocaudal position of the dome minus that of the lung apex (mean of left and right) |
| Change in the height of the lung apex | Mean craniocaudal position of the left and right apices minus that of the fourth thoracic vertebra |
| Change in the height of the heart border | Craniocaudal position of the most lateral point of the heart border minus that of the fourth thoracic vertebra (mean of left and right) |
| Change in transverse cardiac diameter | Difference between the left-right positions of the most lateral points of the left and right heart borders |
| Change in inner thoracic diameter | Difference between the left-right positions of the points on the inner margins of the left and right ribs, taken at the level of the upper margin of the body of the eighth thoracic vertebra |

**Supplementary Table S18.** Direct multiplication of the inspiratory cardiothoracic ratio by the literature ratios, compared with the primary image (post hoc) Percentage points. No image is made for the direct correction.

| (a) Error of the cardiothoracic ratio |  |  |  |  |  |
| **Dataset** | **Pairs** | **Ratio multiplied** | **Direct correction: median error (min to max)** | **Primary image: median error (min to max)** | **Zero-displacement image: median error (min to max)** |
|---|---|---|---|---|---|
| 4D-Lung | 19 | 1.00/(1/1.01) | 0.5067 (0.1328 to 3.1734) | 0.7047 (0.0591 to 2.2937) | 0.8636 (0.0612 to 2.6304) |
| DIR-Lab 4DCT | 8 | 1.00/(1/1.01) | 1.1154 (0.3127 to 2.8080) | 1.1430 (0.2985 to 2.4624) | 0.9808 (0.1682 to 3.3622) |
| DIR-Lab COPDgene | 9 | 1.05/0.95 | 4.0900 (0.5356 to 8.8877) | 4.0965 (0.7436 to 8.8999) | 6.3081 (1.2584 to 13.4457) |
| (b) Per-case difference: error of the direct correction minus error of the primary image (positive when the error of the primary image is smaller) |  |  |  |  |  |
| **Dataset** | **Median difference (min to max)** | **Positive / negative / zero** | **Hodges–Lehmann estimate** | **95 % interval** | **Achieved confidence level** |
| 4D-Lung | −0.0476 (−0.8894 to 1.7809) | 7 / 12 / 0 | −0.0526 | −0.1573 to 0.0534 | 0.9506 |
| DIR-Lab 4DCT | −0.0363 (−0.3016 to 0.8101) | 4 / 4 / 0 | −0.0491 | −0.2307 to 0.4223 | 0.9609 |
| DIR-Lab COPDgene | −0.0122 (−0.3950 to 0.7641) | 4 / 5 / 0 | 0.1323 | −0.2036 to 0.4949 | 0.9609 |

Note: The interval included 0 in all three datasets. The sentence fixed before the values were seen applies to each dataset: from these data it cannot be said that making the image brings the cardiothoracic ratio either closer to or farther from measurement than multiplying by the ratios directly. No test was done, and the three datasets were not pooled. The comparison of the direct correction with the zero-displacement image was not specified and is not read.

**Supplementary Table S19.** Tests of the tools on synthetic volumes.

| **Tool** | **Role** | **Content of the tests** | **Items in the self-test** |
|---|---|---|---|
| field_warp_v03.py | Warping | The inverse of a uniform translation and stretch agrees with the formula; the inverse of a smooth bulge is solved and does not fold; a folding field is not solved or stops; a box moves in the direction in which it was moved; with zero displacement the CT and the masks are identical to the input | 46 |
| make_vertical_field_v02.py | Craniocaudal field and the replacement within the heart | Form of the diaphragm displacement; 0 on a side without a diaphragm surface; the motion caudal to the heart agrees with the formula; the inverse of the column-wise interpolation within 0.001 mm; identical when the orientation of the grid is changed; judgement of a field that does not fold | 45 |
| make_cavity_field_v01.py | Extent of the thoracic cavity | In four orientations of the grid, the extent contains the organs and not the margin of the bones, includes the mediastinum, is open to the caudal end, and does not extend outside the body | 99 |
| make_lateral_compose_v02.py | Thoracic width, lateral widening of the heart, and composition of the fields | The width and the transverse cardiac diameter become the set ratios; the composed field is within 0.001 mm of a separate formula; four orientations of the grid; exclusion by the limit on the lateral determinant | 79 |
| paste_cavity_v02.py | Pasting | Inside the thoracic cavity the warp of the inside, outside it the warp by the width only; three flags identical to a separate formula; no flag with zero displacement | 33 |
| edge_face_v02.py | End-face check | Excluded if a structure of the primary quantity is in the range taken from outside the input; flagged if only the lung is | 44 |
| arrange_measured_v01.py | Re-ordering of the measured side | The layouts of the three datasets are arranged in the same form | 26 |
| run_synth_v03.py | Run of the synthesis (replaced by the fifth version partway through the run on all cases) | List of images, exclusion categories, rule for the stretch, the zero-displacement image identical in all digits to the inspiratory image, records | 55 |
| run_synth_v05.py | Run of the synthesis | The items of the third version, plus: records and quantities identical in all digits when run in parts; the same image is not made twice | 71 |
| make_drr_v2.py | Projection, and the primary quantity and part of the secondary quantities | No self-test. Run on synthetic volumes in the checks of the tools that call it (run of the synthesis; shape of the contours) | — |
| measure_q56_v01.py | Craniocaudal position of the heart, and the anterior-posterior ratio | Ratio 1 for a uniform lift; for a lift that differs between anterior and posterior, the ratio is identical to a separate formula; unchanged by translation; grids of different orientation | 23 |
| copd_rib.py | Diaphragm excursion | No self-test | — |
| measure_q7_v01.py | Shape of the contours | Dice 1 and distance 0 for the same image; a smaller Dice without overlay; a continued run identical to a single run | 38 |
| shuukei_v02.py | Aggregation and the primary test | Numbers of pairs; pairs of the sensitivity analysis; errors; p for pairs with ties and zero differences | 31 |
| make_fov_v01.py | List of field-of-view flags | Columns and the way of counting; stops if the output already exists | 17 |
| sa_no_kukan_v03.py | First analysis not in the registered plan | The estimate, and the interval from the exact distribution | 24 |
| chokusetsu_v01.py | Second analysis not in the registered plan | The correction by multiplying by the ratios, and the interval of the difference | 15 |
| matome_d_v01.py | Summary of the diaphragm excursion | Number of cases, median, minimum, maximum | 18 |
| label_terasu_v02.py | Check of the labels | A case with shifted labels is flagged; the width of the lungs and the width between the ribs are computed with the same statistic | 23 |
| label_miru_v01.py | Images of the flagged cases | Orientation, height of the section, items selected | 11 |
| men_retsu_v04.py | Check of the selection of the diaphragm surface | With the registered selection, the quantities are identical in all digits to those of the measuring tool; the columns added by each selection are counted on volumes with a gap in the liver mask, with the liver below the left lung, with the spleen below the right lung and with the stomach below the left lung; a run in parallel is identical to a single run | 60 |
| men_danmen_v02.py | Sections for inspection by eye | The points drawn agree with the columns of the measuring tool; orientation; the enlarged frame is centred on the most caudal point of the lung base | 22 |

All items passed in the versions listed. The numbers of items are those of the self-test of each tool.

**Supplementary Table S20.**
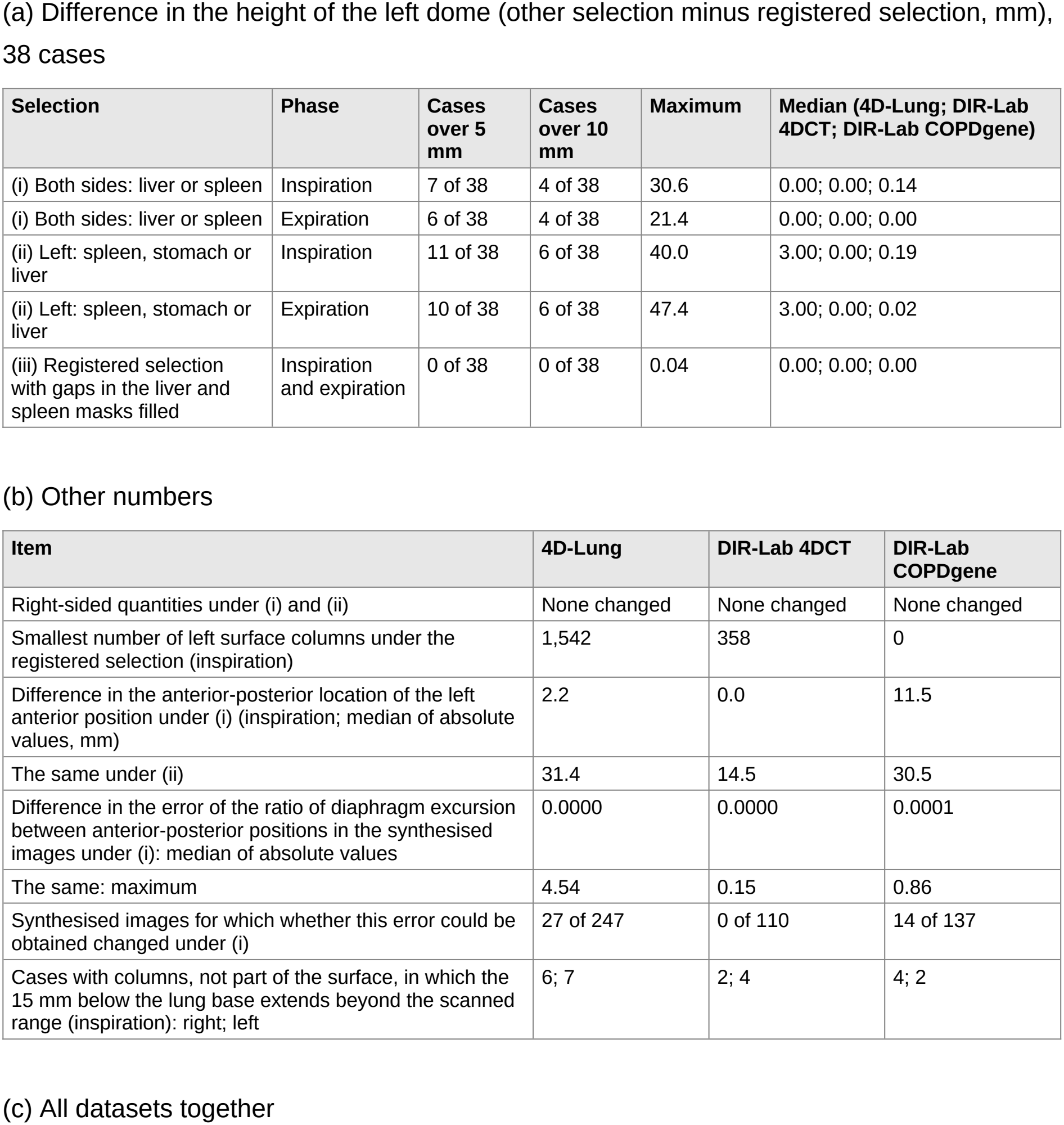
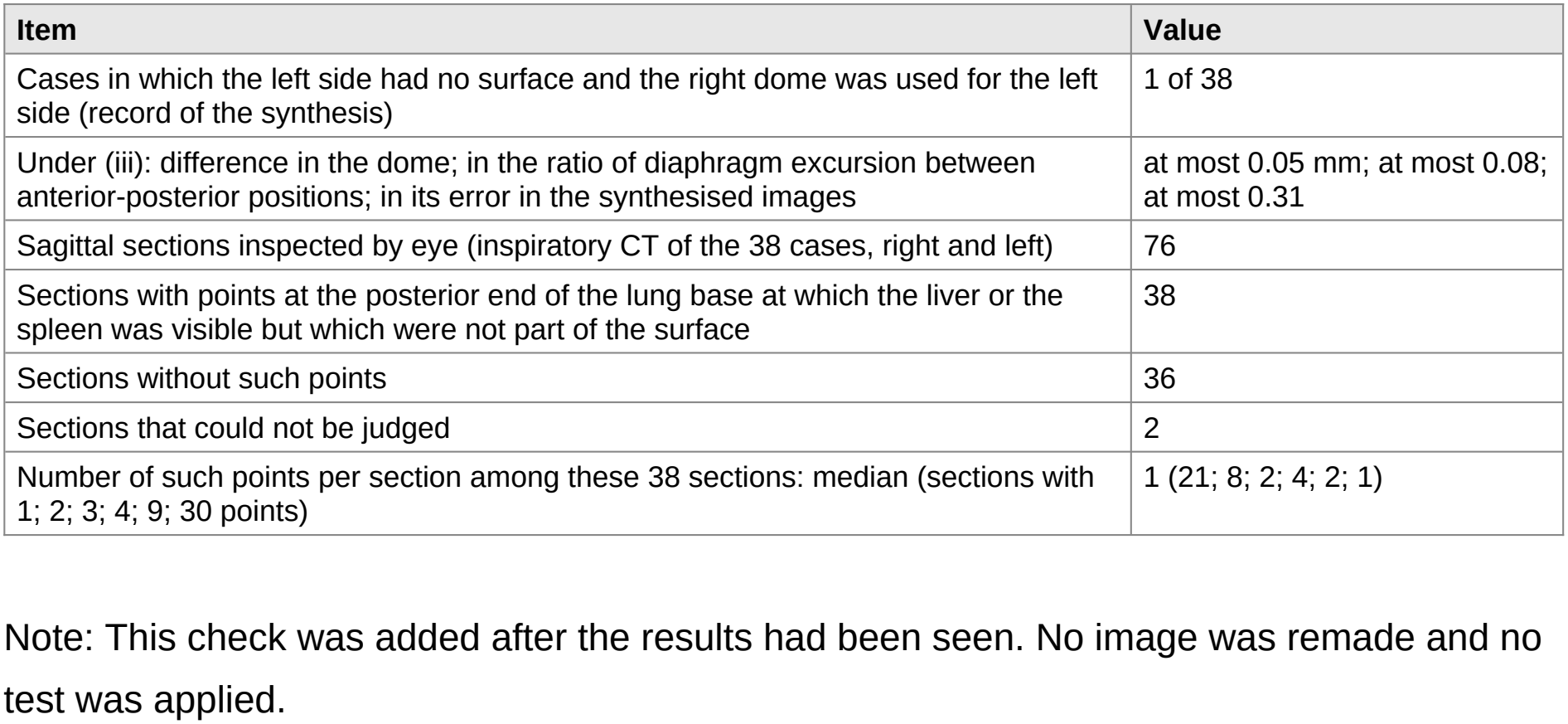
Check of the selection of the diaphragm surface (added after registration; no test)

| (a) Difference in the height of the left dome (other selection minus registered selection, mm), 38 cases |  |  |  |  |  |
| **Selection** | **Phase** | **Cases over 5 mm** | **Cases over 10 mm** | **Maximum** | **Median (4D-Lung; DIR-Lab 4DCT; DIR-Lab COPDgene)** |
|---|---|---|---|---|---|
| (i) Both sides: liver or spleen | Inspiration | 7 of 38 | 4 of 38 | 30.6 | 0.00; 0.00; 0.14 |
| (i) Both sides: liver or spleen | Expiration | 6 of 38 | 4 of 38 | 21.4 | 0.00; 0.00; 0.00 |
| (ii) Left: spleen, stomach or liver | Inspiration | 11 of 38 | 6 of 38 | 40.0 | 3.00; 0.00; 0.19 |
| (ii) Left: spleen, stomach or liver | Expiration | 10 of 38 | 6 of 38 | 47.4 | 3.00; 0.00; 0.02 |
| (iii) Registered selection with gaps in the liver and spleen masks filled | Inspiration and expiration | 0 of 38 | 0 of 38 | 0.04 | 0.00; 0.00; 0.00 |
| (b) Other numbers |  |  |  |  |  |
| **Item** | **4D-Lung** | **DIR-Lab 4DCT** | **DIR-Lab COPDgene** |  |  |
| Right-sided quantities under (i) and (ii) | None changed | None changed | None changed |  |  |
| Smallest number of left surface columns under the registered selection (inspiration) | 1,542 | 358 | 0 |  |  |
| Difference in the anterior-posterior location of the left anterior position under (i) (inspiration; median of absolute values, mm) | 2.2 | 0.0 | 11.5 |  |  |
| The same under (ii) | 31.4 | 14.5 | 30.5 |  |  |
| Difference in the error of the ratio of diaphragm excursion between anterior-posterior positions in the synthesised images under (i): median of absolute values | 0.0000 | 0.0000 | 0.0001 |  |  |
| The same: maximum | 4.54 | 0.15 | 0.86 |  |  |
| Synthesised images for which whether this error could be obtained changed under (i) | 27 of 247 | 0 of 110 | 14 of 137 |  |  |
| Cases with columns, not part of the surface, in which the 15 mm below the lung base extends beyond the scanned range (inspiration): right; left | 6; 7 | 2; 4 | 4; 2 |  |  |
| (c) All datasets together |  |  |  |  |  |
| **Item** | **Value** |  |  |  |  |
| Cases in which the left side had no surface and the right dome was used for the left side (record of the synthesis) | 1 of 38 |  |  |  |  |
| Under (iii): difference in the dome; in the ratio of diaphragm excursion between anterior-posterior positions; in its error in the synthesised images | at most 0.05 mm; at most 0.08; at most 0.31 |  |  |  |  |
| Sagittal sections inspected by eye (inspiratory CT of the 38 cases, right and left) | 76 |  |  |  |  |
| Sections with points at the posterior end of the lung base at which the liver or the spleen was visible but which were not part of the surface | 38 |  |  |  |  |
| Sections without such points | 36 |  |  |  |  |
| Sections that could not be judged | 2 |  |  |  |  |
| Number of such points per section among these 38 sections: median (sections with 1; 2; 3; 4; 9; 30 points) | 1 (21; 8; 2; 4; 2; 1) |  |  |  |  |

Note: This check was added after the results had been seen. No image was remade and no test was applied.

## Supplementary Figure

**Supplementary Fig. S1.**
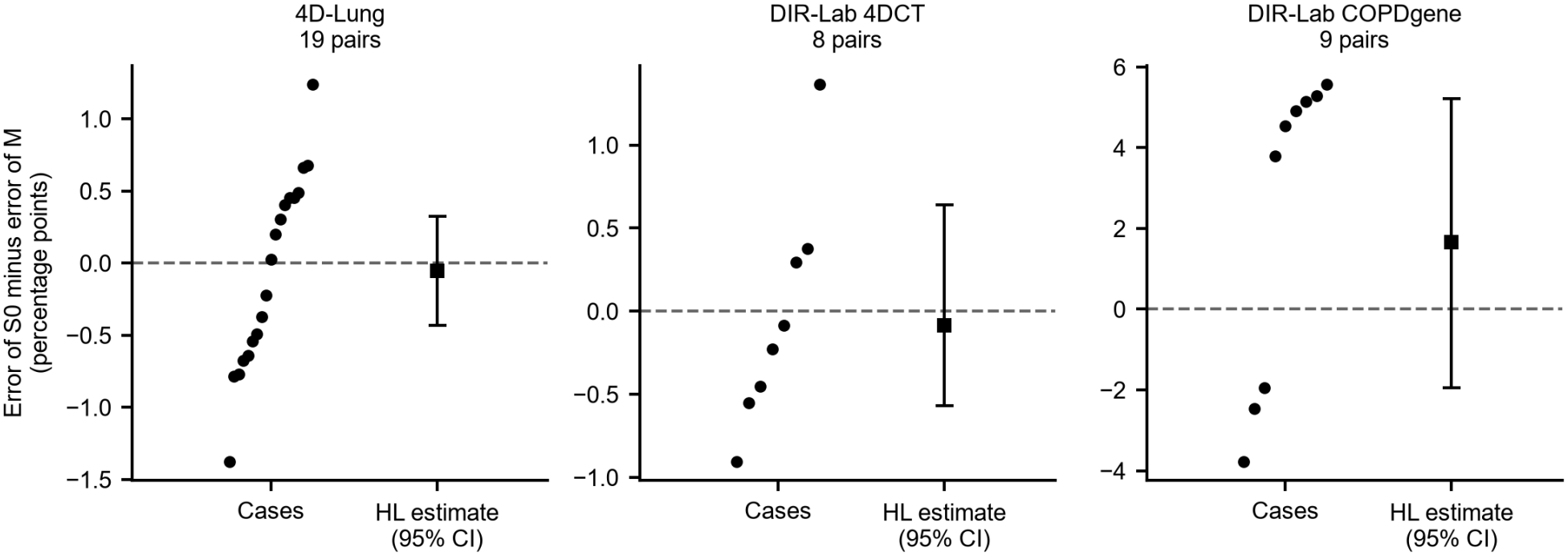
Per-case difference in error (post hoc). Each panel shows one dataset. Points show, for each pair of the primary test, the error of S0 minus the error of M (CTR, percentage points), in ascending order; a positive value means that the error of the primary image was smaller. The square and bars show the Hodges–Lehmann (HL) estimate and the interval obtained from the exact distribution of the Wilcoxon signed-rank statistic. Because the distribution is discrete, the achieved confidence level was at least 95 % (0.9506, 0.9609 and 0.9609). The dashed line marks zero. The vertical scale differs between panels. S0, M and CTR are defined in Figure 3.

